# GABA, Glx and Related Neurometabolites in Narcolepsy and Idiopathic Hypersomnia: A Harmonized Spectroscopy Study

**DOI:** 10.64898/2026.12.13.26370114

**Authors:** Niels T. de Joode, Jari K. Gool, Nathan Cross, Eva M. Van Heese, Mehdi Es-sounni, William Groulx, Jean-Louis Zhao, Marc Baltzan, Michael S.B. Mak, Milan Nigam, Mark I. Boulos, Helge J. Zöllner, Muhammad Saleh, Richard Edden, Rolf Fronczek, Gert Jan Lammers, Christophe Grova, Ysbrand D. Van der Werf, Thien Thanh Dang-Vu

## Abstract

**Introduction:** Narcolepsy type 1 (NT1), narcolepsy type 2 (NT2) and idiopathic hypersomnia (IH) are central disorders of hypersomnolence (CDH). The neurometabolic effects of hypocretin deficiency in NT1 remain unclear, and NT2 and IH lack reliable biomarkers. Structural and functional alterations have been observed in default mode network regions of CDH patients, yet neurochemical drivers remain under-investigated. We investigated whether neurometabolites in medial prefrontal cortex (mPFC) and posterior cingulate cortex (PCC) differ between CDH groups and healthy controls (HC), relate to symptom burden, and aid in subtype differentiation.

**Methods:** In this harmonized multicenter study, CDH patients (NT1 n=20, NT2 n=15, IH n=28) and HC (rested n=19; partially sleep-deprived (four hours) n=17) underwent GABA-edited MEGA-PRESS at 3T. Glutamate+glutamine (Glx), GABA+, their excitatory-inhibitory ratio (EI; Glx/GABA+), total N-acetylaspartate (tNAA), total choline (tCho) and myo-inositol (mI) were analysed with linear mixed models correcting for age, sex, site and IQ (FDR-corrected). Partial correlations assessed clinical associations. Covariate-adjusted receiver operating characteristic (ROC) analyses quantified diagnostic discrimination.

**Results:** No Glx or GABA+ differences between CDH groups and rested HC survived FDR correction. NT1 showed higher PCC mI than rested HC (Δ=2.31, p_FDR_=0.047). Higher mPFC tNAA related to poorer sleep quality (r=0.38, p_FDR_=0.021) across CDH. Within NT2, lower mPFC EI related to poorer sleep quality (r=-0.90, p_FDR_=0.012). In IH, there was a trend for a positive correlation between PCC GABA+ and EDS duration (r=0.89, p_FDR_=0.052). Exploratory analyses showed some marginally significant metabolite differentiation between CDH subtypes: AUCs were highest for PCC tCho in NT2 vs IH (0.77, p=0.073) and mPFC mI in NT1 vs NT2 (0.70, p=0.066).

**Conclusions:** With the exception of PCC mI in NT1, no other neurotransmitter differences emerged between CDH groups and rested HC. Metabolites in the mPFC related to sleep quality across CDH (tNAA) and within NT2 (EI ratio). Discrimination between subtypes was highest for mPFC metabolites in NT1 versus NT2 and PCC metabolites in NT2 versus IH. These results suggest that neurometabolic assessments may complement clinical criteria in CDH subtype classification.

## 1. Introduction

Central disorders of hypersomnolence (CDH) are chronic neurological conditions characterized by excessive daytime sleepiness (EDS) and include narcolepsy type 1 (NT1), narcolepsy type 2 (NT2), and idiopathic hypersomnia (IH). NT1 is defined by cataplexy and low or absent cerebrospinal fluid (CSF) hypocretin levels. Both narcolepsy types typically show multiple sleep-onset REM periods (SOREMPs) on the Multiple Sleep Latency Test (MSLT) or, in case of NT1, during nocturnal polysomnography. NT2 and IH, however, lack cataplexy and hypocretin deficiency. IH may present with short sleep latency in absence of SOREMPs, or prolonged daily sleep time (typically ≥ 11 hours). IH is often accompanied by unrefreshing sleep and sleep ‘drunkenness’. Differentiating NT2 from IH can be particularly challenging, as both lack stable biomarkers^1–4^.

Functional neuroimaging studies have revealed brain alterations in NT1, especially in default mode network (DMN) regions such as the medial prefrontal cortex and posterior cingulate^5–9^. Activation across these regions is normally associated with EDS in these individuals^10^. Studies assessing brain metabolism with fluorodeoxyglucose positron emission tomography (FDG-PET) reported glucose hypometabolism in regions of the DMN in NT1 compared to NT2 and healthy controls (HC)^11,12^. Emerging evidence also suggests that disruptions in DMN connectivity may contribute to EDS in IH compared to HC. Specifically, IH has been associated with lower functional connectivity in the anterior DMN and increased cortical thickness and volume in posterior DMN hubs like the precuneus^13^.

While functional imaging has advanced our understanding of hypersomnolence disorders, few studies have examined neurochemical alterations in CDH. Metabolites such as gamma-aminobutyric acid (GABA), glutamate+glutamine (Glx), *N-acetylaspartate* (NAA), and choline can be non-invasively quantified using magnetic resonance spectroscopy (MRS). GABA and Glx are key indicators of excitatory-inhibitory balance and may reflect functional differences, while NAA and choline serve as markers of neuronal viability and membrane turnover, and mI is regarded as a glial marker^14,15^, together indicating structural and glial properties.

Early single-voxel MRS studies reported lower NAA relative to creatine in the hypothalamus of people with NT1 compared to HC, a direction indicating neuronal loss or damage^16,17^. Tonon et al. found no such reduction in the thalamus or parietal-occipital cortex, suggesting that abnormalities reported in cortical regions by other imaging techniques are more likely functional than degenerative^17^. Later work found higher GABA levels in NT1 compared to HC in the medial prefrontal cortex (mPFC)^18^ using short-TE MRS at 3T. A study using GABA-edited MRS at 3T by Gao et al. (2024) reported higher GABA+ (GABA + co-edited macromolecules)/Glx ratios in the medial prefrontal cortex of people with NT1 during N2 sleep compared to HC, primarily driven by increased GABA concentrations^19^. This neurochemical imbalance was negatively correlated with cognitive performance and REM sleep latency, linking altered inhibitory-excitatory balance to cognitive dysfunctioning and increased REM propensity. Although MRS evidence is limited for NT2 and absent for IH, in vitro studies show that CSF from individuals with these conditions, as well as NT1, enhances the effect of GABA on GABA-A receptors. This points to stronger inhibitory signalling across CDH, but at the level of receptor sensitivity rather than transmitter concentration^20,21^, although this is not consistently observed^22^. Spectroscopy measures concentration, so the direct evidence for a concentration difference in CDH comes from the NT1 studies above, which reported higher mPFC GABA and a shift toward relatively increased inhibition. Whether NT2 and IH show a comparable concentration difference, despite normal hypocretin levels, has not been tested. Additional evidence from Poryazova et al. (2009) showed lower myo-inositol (mI) levels in the right amygdala of individuals with NT1 vs HC, and strong negative correlations between mI/Cr and NAA/Cr across the amygdala and hypothalamus for NT1. Given that mI is a glial marker and is involved in intracellular signaling and NAA reflects neuronal integrity, these findings support dysfunction in hypothalamo-amygdala pathways in NT1^23^.

Prior studies have often been limited by small sample sizes, restricting the ability to explore associations between neurometabolite levels and clinical variables such as hypersomnia severity, age of onset/duration of EDS, or severity of anxiety and depressive symptoms. Additionally, most reports have focused primarily on NT1 compared to well-rested HC, often excluding NT2 and IH. Given previous findings of DMN structural connectivity based alterations in IH and possible disruptions in NT2, assessing neurometabolite levels across NT1, NT2, and IH may help identify subtype-specific neurochemical profiles. Crucially, few studies have addressed whether neurometabolic alterations reflect underlying pathology or are influenced by the acute or chronic experience of sleepiness. Research in healthy individuals suggests that reduced or disrupted sleep can alter neurometabolite levels, including GABA and Glx, with associated impairments in cognitive performance^24–26^. This highlights the importance of disentangling disorder-specific differences from state-dependent changes due to sleepiness, both in hypersomnolent populations and HC.

Therefore, the primary aim of this study was to investigate neurometabolite levels using MEGA-PRESS spectroscopy in a well-characterised, multicentre sample of NT1, NT2, and IH patients, as well as HC scanned following both a well-rested night and a night of partial sleep deprivation. We focused on two DMN hubs, the mPFC and posterior cingulate cortex (PCC), to determine whether neurometabolite variations differentiate between groups and provide insight into the neurochemical basis of hypersomnolence. We further assessed how neurometabolite concentrations relate to subjective sleep quality, symptom severity and chronicity, and mood symptoms, to clarify the clinical relevance and heterogeneity of hypersomnolence disorders. We expected all three patient groups to show greater inhibitory tone in the mPFC relative to well-rested HC, with higher GABA+ and a lower Glx/GABA+ (EI) ratio, most pronounced in NT1 and intermediate in NT2 and IH, and expected these alterations to be associated with daytime sleepiness and symptom duration. We also expected partial sleep deprivation in HC to reduce GABA+ and Glx within DMN hubs, separating disorder-specific from state-dependent effects. Finally, we explored whether these metabolite profiles carry diagnostic potential for distinguishing between subtypes.

## 2. Material and Methods

### 2.1. Participants

This harmonized multicenter study was conducted at Concordia University and the Centre de recherche de l’Institut universitaire de gériatrie de Montréal (CRIUGM, Montreal, Canada), and Amsterdam University Medical Centers (Amsterdam UMC), Sleep-Wake Centre SEIN (Heemstede, the Netherlands), Spinoza Centre for Neuroimaging (Amsterdam, the Netherlands). Recruitment occurred through clinical referrals and targeted advertisements (in particular through patient associations). CDH diagnoses followed The International Classification of Sleep Disorders, Third Edition - Text Revision (ICSD-3-TR)^27^. Inclusion of all participants was reviewed by a neurologist with expertise in sleep medicine.

Participants were excluded in case of systemic, neurological (other than CDH), or major psychiatric disorders, traumatic brain injury, encephalopathy, previous intracranial surgery, or substance abuse. Additional exclusion criteria comprised any other sleep disorder, as assessed using standardized screening for sleep pathology: 1) REM sleep behavior disorder (RBD) was screened using the Single-Question Screen for RBD^28^; 2) restless legs syndrome with the Restless Legs Syndrome Screening Questionnaire (score > 6)^29^; 3) obstructive sleep apnoea (OSA) risk with the STOP-Bang Questionnaire (score > 4)^29,30^; 4) and insomnia severity with the Insomnia Severity Index (score > 14)^31^. The presence of RBD, PLMD and OSA was objectively ruled out during the overnight PSG. Participants were additionally excluded for circadian rhythm disorders, habitual short sleep (< 6 h/night), irregular sleep-wake schedules, or night-shift work during the preceding month. Standard MRI contraindications (e.g., claustrophobia, metallic implants) also applied. Use of psychotropic or sleep-affecting medications (including anti-depressants) was discontinued ≥ 1 week before scanning, while stimulant medications were withdrawn 48h before the experimental visit. Alcohol and caffeine intake were prohibited 24h prior to the experimental visit.

All participants provided written informed consent in accordance with the Declaration of Helsinki, and the study was approved by local ethical committees at each site.

### 2.2. Experimental design and sleep conditions

This study formed part of a larger multimodal imaging protocol investigating the neural mechanisms underlying CDH across the two sites in Montreal and Amsterdam. Procedures followed harmonized acquisition and behavioral protocols to ensure cross-site comparability. Before imaging, participants were monitored for one week using actigraphy and sleep diaries to confirm adherence to regular sleep schedules.

Healthy control participants completed two imaging sessions: one following a habitual night of sleep with at least seven hours of sleep (well-rested condition) and another following partial sleep deprivation, restricted to four hours of total sleep opportunity between 00:00 and 04:00 (sleep restriction). Amsterdam participants slept at home and were woken at 04:00 by a telephone call from a researcher, who then called hourly to confirm that they had remained awake. Montreal participants slept in the sleep laboratory and were woken at 04:00 by a sleep technician, who monitored wakefulness continuously thereafter. The order of sessions was counterbalanced across participants, with at least two weeks between scanning sessions. Individuals with CDH completed a single imaging session after a habitual night of sleep.

### 2.3. Clinical measures

At each visit, participants completed validated questionnaires assessing subjective sleep quality, daytime sleepiness, mood, and cognitive performance, followed by neuroimaging and behavioral testing. All sessions were conducted in the afternoon to minimize circadian influences on neurometabolite levels and vigilance. Questionnaires included the Epworth Sleepiness Scale (ESS)^32^, Pittsburgh Sleep Quality Index (PSQI)^33^, Hypersomnolence Severity Index (HSI), and Sleep Inertia Questionnaire (SIQ)^34^, as well as the Hospital Anxiety and Depression Scale (HADS)^35^ for mood assessment. Estimated verbal intelligence quotient (IQ) was derived from the National Adult Reading Test (NART)^36–39^. Clinical characterization further included age at onset and duration of excessive daytime sleepiness. Both were extracted from the medical file, where they had been recorded by the treating physician at the time of diagnosis, and verified with the participant at inclusion.

### 2.4. MRI acquisition and voxel placement

All data were acquired on 3T MRI systems using harmonized structural and spectroscopy protocols across sites. At the Amsterdam UMC / Spinoza Centre for Neuroimaging (Amsterdam, the Netherlands), imaging was performed on a Philips 3 T Ingenia CX scanner (Philips Healthcare, Best, The Netherlands) equipped with a 32-channel head coil. A T1-weighted 3D MP-RAGE sequence was acquired for anatomical reference (TR=6.48 ms, TE=2.96 ms, TI=900 ms, flip angle=9°, FOV=256 × 256 × 211 mm³, voxel size=1 mm isotropic). At CRIUGM (Montreal, Canada), scanning was conducted on a Siemens 3 T Prisma-fit system (Siemens Healthineers, Erlangen, Germany) using a 32-channel head coil. High-resolution T1-weighted MPRAGE images were collected (TR=2400 ms, TE=2.17 ms, TI=1000 ms, flip angle=8°, FOV=224 mm, matrix=224 × 224, 176 slices, 1 mm isotropic resolution) with GRAPPA acceleration (factor=2).

In both sites, GABA-edited MEGA-PRESS spectroscopy^40,41^ was used to quantify GABA+ levels in the mPFC and PCC (TE/TR=68/2000 ms, voxel size=30 × 30 × 30 mm³, bandwidth=2000 Hz, vector size=2048, 320 transients) using a vendor-standardized sequence implementation^42^. Editing pulses (duration 15 ms) were applied at 1.9 ppm (ON) and 7.5 ppm (OFF). Unsuppressed water reference scans were acquired for eddy-current correction and absolute quantification. Voxel placement was guided by the T1-weighted images and optimized to maximize gray-matter coverage of the target region while avoiding the corpus callosum (Figure 1A).

**Figure 1.**
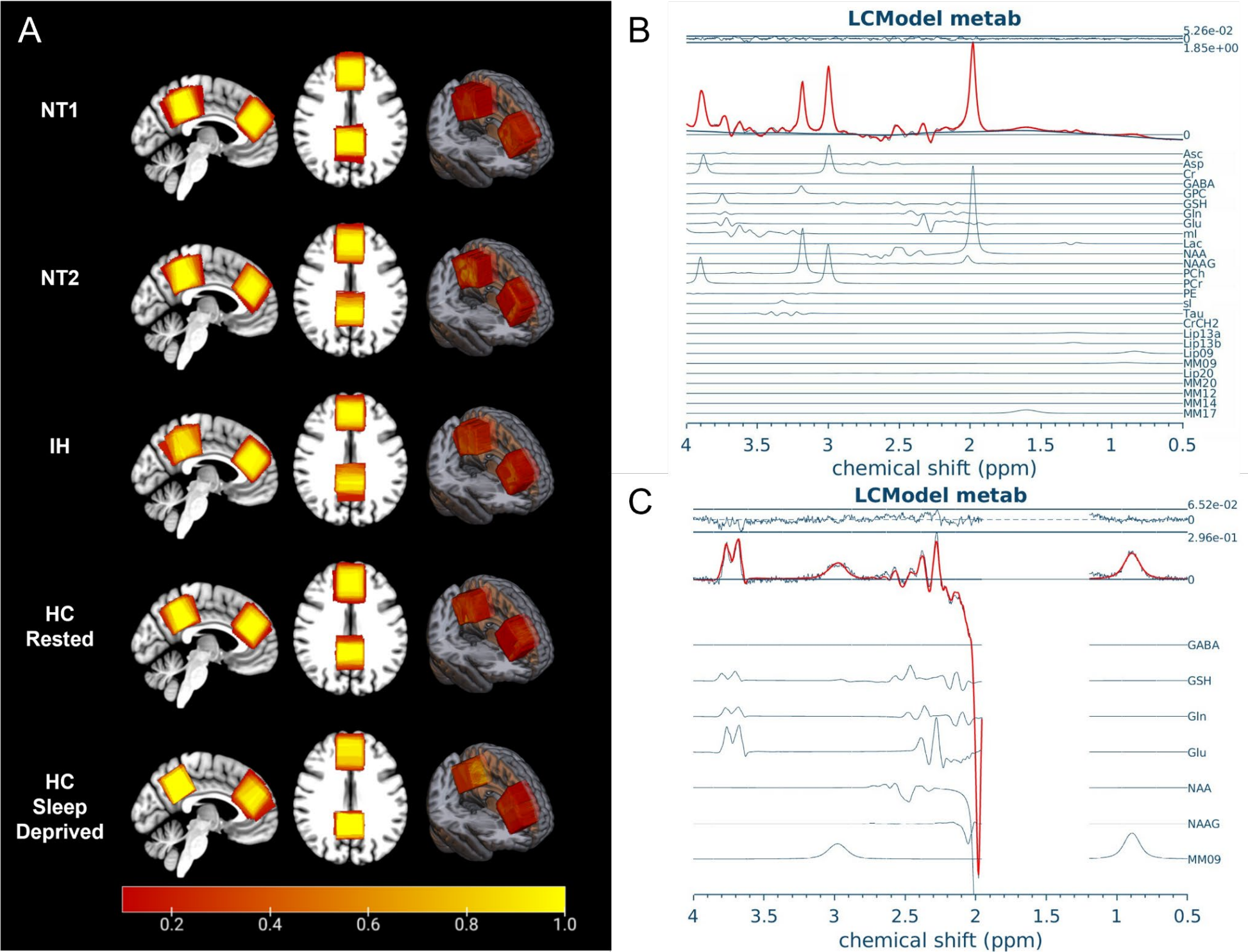
Voxel placement and representative spectra. A. Group-level voxel placement overlap maps for the medial prefrontal cortex and posterior cingulate cortex. Warmer colors indicate higher voxel overlap across participants within each diagnostic group (NT1, NT2, IH, well-rested HC, and partially sleep-deprived HC). Maps are displayed in MNI space and demonstrate consistent voxel positioning across groups. B. Representative model fit for the edit-OFF sub-spectrum. The fitted spectrum (red) is overlaid on the raw data (blue), with individual metabolite basis functions shown below. C. Representative model fit for the difference-edited (diff1) sub-spectrum isolating GABA⁺, with the same overlay convention and the contributing basis functions shown below. Both sub-spectra were modelled with the same linear-combination algorithm using Osprey’s LCModel wrapper. For the difference spectrum, the range 1.2 to 1.95 ppm was excluded from the fitting optimization to limit the influence of unwanted lipid and macromolecule signals, visible as a gap in the plotted fit range. *Abbreviations: CDH, central disorders of hypersomnolence; diff1, MEGA-PRESS difference spectrum; GABA⁺, gamma-aminobutyric acid plus macromolecules; Glx, glutamate plus glutamine; HC, healthy control; IH, idiopathic hypersomnia; mPFC, medial prefrontal cortex; MNI, Montreal Neurological Institute; NT1, narcolepsy type 1; NT2, narcolepsy type 2; PCC, posterior cingulate cortex; ppm, parts per million*.

### 2.5. Preprocessing of MR data and analyses

#### 2.5.1. Spectral quantification

All spectroscopy data were processed using Osprey (version 2.10), a fully automated and open-source toolbox for magnetic resonance spectroscopy analysis^43^. Preprocessing steps included spectral registration, eddy-current correction, frequency and phase alignment, and residual water removal. Metabolite quantification was performed using linear-combination modeling based on a simulated basis set of edited and co-edited metabolites and macromolecules leveraging Osprey’s LCModel wrapper^44,45^. For the difference spectrum, the range 1.2 to 1.95 ppm was excluded from the fitting optimization to limit the influence of lipid and macromolecule signals. Our primary metabolites of interest were GABA+ from the edited spectrum, Glx from the off-spectrum, the Glx-to-GABA+ ratio as an index of excitatory-inhibitory balance (EI = Glx/GABA+; higher values indicate greater excitatory tone), and secondary metabolites related to structural and glial properties (total N-acetylaspartate (tNAA), total Choline (tCho), mI, from the off-spectrum)^46,47^.

Metabolite concentrations were expressed in two complementary ways. Primary outcomes were water-scaled, tissue-corrected absolute concentrations, which avoid the assumption that tCr is stable across groups and conditions, an assumption that is difficult to defend when energy metabolism may be affected by sleep deprivation. Ratios to total creatine (tCr) are reported in the supplementary material, since they are less sensitive to vendor differences in scaling and aid comparability with earlier work^48–51^.

#### 2.5.2. Quality control

To ensure data quality and reproducibility, strict exclusion criteria were applied in accordance with MRSinMRS reporting standards^52^ (Table S1). Spectra were excluded if they showed a creatine signal-to-noise ratio below 10, a water full-width at half-maximum (FWHM) above 13 Hz, or poor voxel placement. In the remaining spectra, individual metabolite values were set to missing when their Cramér-Rao lower bound (CRLB) exceeded 15% for Glx or 20% for GABA+, tNAA, tCr, tCho and mI. Voxel placement was visually verified by two independent raters to ensure correct positioning within the mPFC and PCC. All spectra were further inspected visually to identify artifacts such as motion-induced distortions, baseline irregularities, or spurious peaks.

### 2.6. Statistical analysis

#### 2.6.1. Model specification

The full analysis plan was preregistered on the Open Science Framework (OSF; https://osf.io/83vqt/) prior to data analysis. We used linear mixed-effects models rather than the registered ANCOVA, to accommodate the repeated control sessions and a diagnosis-by-condition interaction; this and other minor deviations are described in full in the Supplementary Material.

All statistical analyses were conducted in R (version 4.3.1). For each metabolite and voxel, a linear mixed-effects model (LMM) was fitted using the lmerTest package (v3.1.3). The dependent variable represented the metabolite concentration, expressed either as a tissue-corrected, water-scaled absolute value (primary outcome) or as a total-creatine-normalized ratio (secondary outcome; Supplementary Material). Each model included diagnostic group (NT1, NT2, IH, HC) and condition (rested vs partially sleep-deprived) as fixed effects, and their interaction tested whether disorder-related alterations differed from those induced by acute sleep restriction. Age, sex, site, and IQ were included as covariates, and subject was modeled as a random intercept to account for repeated sessions in HC. For the model coefficients, denominator degrees of freedom and p values were computed using the Satterthwaite approximation^53^.

#### 2.6.2. Planned contrasts and multiple comparison correction

Inference focused on a priori, covariate-adjusted contrasts derived from the fitted LMMs using estimated marginal means (emmeans) (v1.10.1), with degrees of freedom computed using the Kenward-Roger method. Three predefined contrast families were evaluated: (i) pairwise comparisons of HC (rested) against each patient group (NT1, NT2, IH) and between patient groups to test for disorder-related differences; (ii) HC (partially sleep-deprived) vs each patient group separately to determine whether sleep restriction mimicked hypersomnolence-related alterations; and (iii) HC (rested) vs HC (partially sleep-deprived) to assess state-dependent effects.

To control for multiple testing, false discovery rate (FDR) correction using the Benjamini-Hochberg procedure was applied. Specifically, p-values were adjusted across all contrasts tested for a given metabolite and voxel within each contrast family (i, ii, or iii), ensuring control of type I error while preserving sensitivity to localized effects. For completeness, both uncorrected and FDR-adjusted p values, together with fixed-effect estimates and 95 % Wald confidence intervals, are reported for each tested effect^54^.

#### 2.6.3. Clinical associations

To evaluate the clinical relevance of neurometabolite alterations, we examined associations between metabolite levels and clinical measures in patients with NT1, NT2, and IH. Primary sleep related variables included the ESS, PSQI, MSLT sleep latency, HSI, and EDS duration. Secondary exploratory variables included the SIQ, HADS depression and anxiety subscales, and the total number of sleep onset REM periods on the MSLT. Partial correlations were computed as the correlation of the residuals after regressing both metabolite and clinical measures on age, sex, site, and IQ score, with the degrees of freedom reduced by the number of covariate parameters. Analyses were performed in the combined CDH sample and, when n ≥ 10, within each diagnostic group. P-values were FDR corrected within each metabolite-voxel block across clinical variables, with primary measures constituting the main inferential family and secondary measures reported as exploratory.

#### 2.6.4. Exploratory analyses and diagnostic discrimination

To assess diagnostic discrimination, we computed covariate-adjusted areas under the receiver operating characteristic (ROC) curve (AUC) separately for each voxel and metabolite, to evaluate how well individual metabolite measures distinguished between clinically relevant disorder pairs (NT1 vs IH, NT2 vs IH, NT1 vs NT2). Within each comparison, the metabolite was regressed on age, sex, site, and IQ score, and the AUC was computed from the residuals; it is reported together with the group with higher values^55,56^. Significance was assessed with a two-sided permutation test (2000 permutations of the group labels). Comparisons of each patient group with well-rested HC were analysed in the same way (Supplementary Table S4).

## 3. Results

### 3.1. Sample size and quality control

Of the 96 adults (18-65 years) with a confirmed CDH and 33 HC enrolled in a larger study protocol, MRS was acquired in a subset because of scan-time constraints, comprising 21 participants with NT1, 18 with NT2, 28 with IH, and 21 HCs (rested; 18 partially sleep-deprived) for the mPFC voxel, and 10 NT1, 10 NT2, 10 IH, and 9 HCs (rested; 4 partially sleep-deprived) for the PCC voxel before quality control.

After quality control, the final MRS dataset included 20 participants with NT1, 15 with NT2, 28 with IH, and 19 HC (rested; 17 partially sleep-deprived) for the mPFC voxel, and 9 NT1, 8 NT2, 10 IH, and 9 HC (rested; 4 partially sleep-deprived) for the PCC voxel. Voxel placement was consistent across diagnostic groups in both the mPFC and PCC, with high group-level overlap in MNI space (Figure 1A). Representative LCModel fits for the standard and difference-edited (diff1) spectra showed clear peak separation and reliable GABA+ editing (Figure 1B, C). Ten spectra were excluded because of poor voxel placement (mPFC 7, PCC 3); no spectra were removed for low signal-to-noise ratio (<10) or excessive water linewidth (>13 Hz). For eight spectra (5.8%), individual metabolite concentrations exceeding set CRLB thresholds were set to missing for the affected metabolite, while the participant was retained in analyses of all remaining metabolites. Spectral quality measures did not differ between groups in either voxel, confirming consistent acquisition quality; tissue fractions differed between groups in the mPFC voxel (Table S2).

### 3.2. Demographics and clinical characterization

Groups did not differ in age, but sex distribution varied, with a higher proportion of female participants in the patient groups, and IQ scores were slightly higher in controls. As expected, patient groups showed elevated daytime sleepiness and hypersomnolence severity, and worse sleep quality and sleep inertia, compared with controls. Within CDH participants, mean MSLT sleep latency was shortest in narcolepsy and longest in IH, while SOREMP count distinguished NT1 and NT2 from IH. Age at onset and duration of excessive daytime sleepiness did not differ significantly across patient groups. Depression and anxiety symptoms were higher in patients than in HC (Table 1).

**Table 1.**
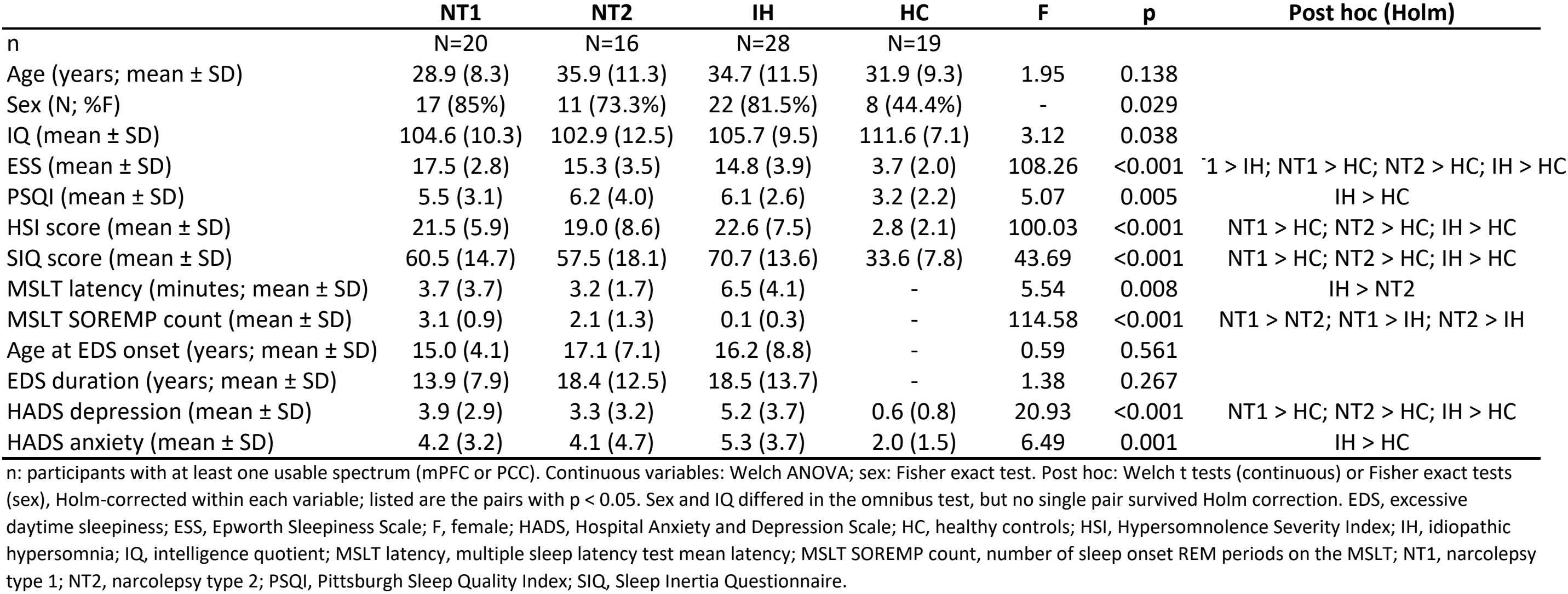
Demographic, clinical, and sleep characteristics across NT1, NT2, IH, and well-rested HC.

|  | **NT1** | **NT2** | **IH** | **HC** | **F** | **p** | **Post hoc (Holm)** |
|---|---|---|---|---|---|---|---|
| n | N=20 | N=16 | N=28 | N=19 |  |  |  |
| Age (years; mean ± SD) | 28.9 (8.3) | 35.9 (11.3) | 34.7 (11.5) | 31.9 (9.3) | 1.95 | 0.138 |  |
| Sex (N; %F) | 17 (85%) | 11 (73.3%) | 22 (81.5%) | 8 (44.4%) | - | 0.029 |  |
| IQ (mean ± SD) | 104.6 (10.3) | 102.9 (12.5) | 105.7 (9.5) | 111.6 (7.1) | 3.12 | 0.038 |  |
| ESS (mean ± SD) | 17.5 (2.8) | 15.3 (3.5) | 14.8 (3.9) | 3.7 (2.0) | 108.26 | <0.001 | [illegible]1 > IH; NT1 > HC; NT2 > HC; IH > HC |
| PSQI (mean ± SD) | 5.5 (3.1) | 6.2 (4.0) | 6.1 (2.6) | 3.2 (2.2) | 5.07 | 0.005 | IH > HC |
| HSI score (mean ± SD) | 21.5 (5.9) | 19.0 (8.6) | 22.6 (7.5) | 2.8 (2.1) | 100.03 | <0.001 | NT1 > HC; NT2 > HC; IH > HC |
| SIQ score (mean ± SD) | 60.5 (14.7) | 57.5 (18.1) | 70.7 (13.6) | 33.6 (7.8) | 43.69 | <0.001 | NT1 > HC; NT2 > HC; IH > HC |
| MSLT latency (minutes; mean ± SD) | 3.7 (3.7) | 3.2 (1.7) | 6.5 (4.1) | - | 5.54 | 0.008 | IH > NT2 |
| MSLT SOREMP count (mean ± SD) | 3.1 (0.9) | 2.1 (1.3) | 0.1 (0.3) | - | 114.58 | <0.001 | NT1 > NT2; NT1 > IH; NT2 > IH |
| Age at EDS onset (years; mean ± SD) | 15.0 (4.1) | 17.1 (7.1) | 16.2 (8.8) | - | 0.59 | 0.561 |  |
| EDS duration (years; mean ± SD) | 13.9 (7.9) | 18.4 (12.5) | 18.5 (13.7) | - | 1.38 | 0.267 |  |
| HADS depression (mean ± SD) | 3.9 (2.9) | 3.3 (3.2) | 5.2 (3.7) | 0.6 (0.8) | 20.93 | <0.001 | NT1 > HC; NT2 > HC; IH > HC |
| HADS anxiety (mean ± SD) | 4.2 (3.2) | 4.1 (4.7) | 5.3 (3.7) | 2.0 (1.5) | 6.49 | 0.001 | IH > HC |

n: participants with at least one usable spectrum (mPFC or PCC). Continuous variables: Welch ANOVA; sex: Fisher exact test. Post hoc: Welch t tests (continuous) or Fisher exact tests (sex), Holm-corrected within each variable; listed are the pairs with p < 0.05. Sex and IQ differed in the omnibus test, but no single pair survived Holm correction. EDS, excessive daytime sleepiness; ESS, Epworth Sleepiness Scale; F, female; HADS, Hospital Anxiety and Depression Scale; HC, healthy controls; HSI, Hypersomnolence Severity Index; IH, idiopathic hypersomnia; IQ, intelligence quotient; MSLT latency, multiple sleep latency test mean latency; MSLT SOREMP count, number of sleep onset REM periods on the MSLT; NT1, narcolepsy type 1; NT2, narcolepsy type 2; PSQI, Pittsburgh Sleep Quality Index; SIQ, Sleep Inertia Questionnaire.

### 3.3. Group comparisons

#### 3.3.1. Well-rested healthy controls versus CDH participants

In the mPFC, no differences in GABA+, Glx, or the EI ratio were observed between rested HC and any of the CDH groups after correction for multiple comparisons. Uncorrected comparisons within the CDH groups showed higher GABA+ (Δ=1.53, SE=0.75, t=2.04, p=0.046, p_FDR_=0.27) and a lower EI ratio (Δ=−0.64, SE=0.27, t=−2.34, p=0.022, p_FDR_=0.13) in NT1 than in IH, in the direction of relatively greater inhibitory tone in NT1, but neither survived correction. Glx did not differ across groups (Table 2, Figure 2A).

**Figure 2.**
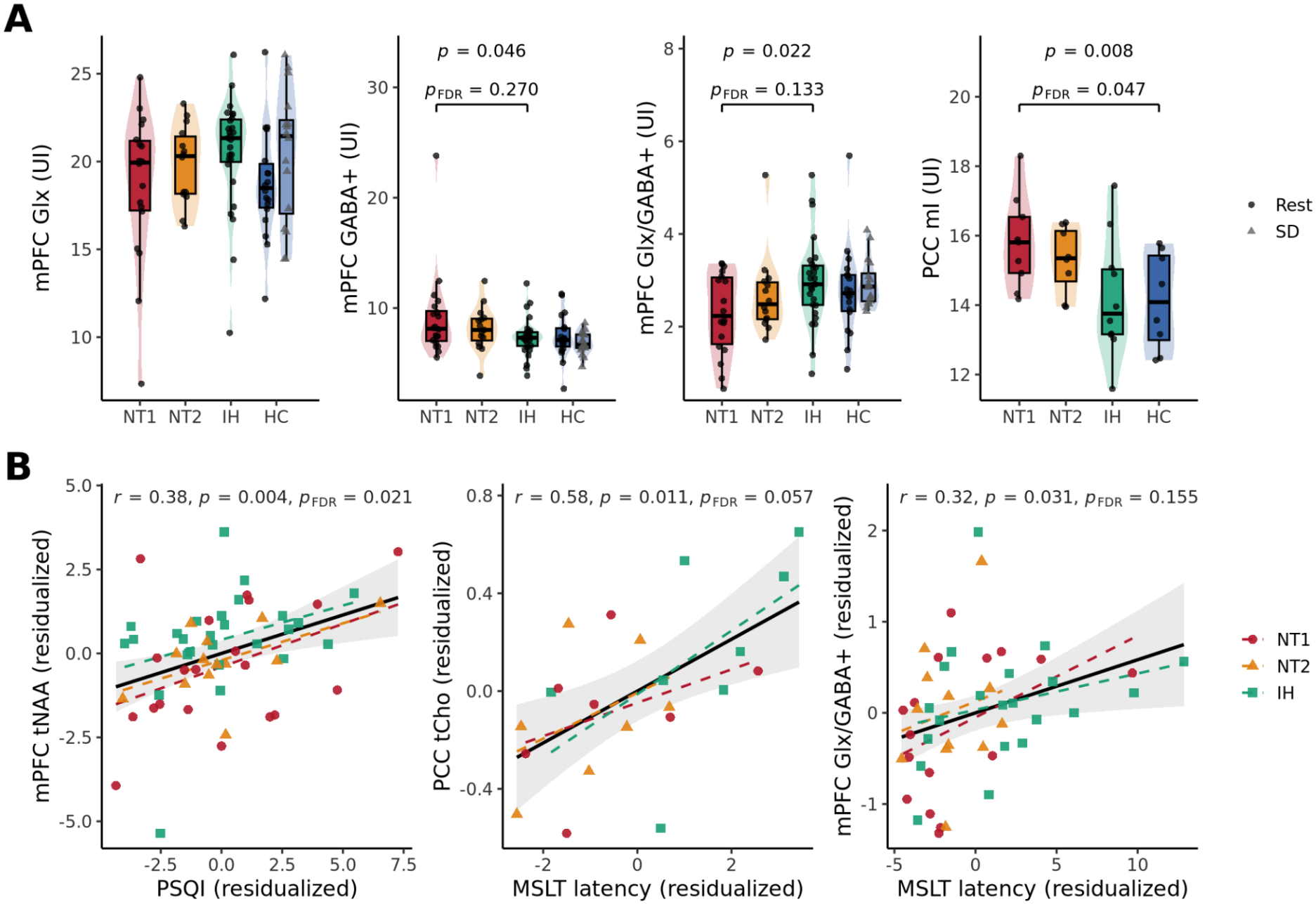
Group differences in metabolites and preregistered clinical associations. A. Group comparisons of metabolites. Violin–box plots show mPFC Glx, GABA⁺, and the excitatory–inhibitory (EI) ratio, and PCC myo-inositol (mI), across NT1, NT2, IH, and healthy controls (HC). Points display individual data; boxes denote the median and interquartile range. Partially sleep-deprived HC (SD) are displayed only for mPFC (grey triangles) but not interpreted, due to the low number of participants. Uncorrected pairwise differences showed higher GABA⁺ in NT1 relative to IH and a lower EI ratio in NT1 relative to IH, although neither remained significant after FDR correction. PCC mI was higher in NT1 than in rested HC, the only group difference that survived FDR correction. Brackets mark pairwise contrasts with uncorrected p < 0.05 and show both uncorrected and FDR-corrected p values. B. Preregistered clinical–metabolite associations (ALL CDH). Partial correlations adjusted for age, sex, site, and IQ. Lines show fitted regressions for CDH combined, with subgroup lines (NT1, NT2, IH) shown for reference. Left: Higher mPFC tNAA correlated with poorer sleep quality (PSQI). Center: Higher PCC tCho correlated with longer MSLT latency (not significant after FDR correction). Right: Higher mPFC EI ratio correlated with longer MSLT latency (not significant after FDR correction). Statistics in each panel: partial r, uncorrected p and FDR-corrected p. *Abbreviations: CDH, central disorders of hypersomnolence; EI ratio, excitatory–inhibitory ratio (Glx/GABA⁺); ESS, Epworth Sleepiness Scale; FDR, false discovery rate; GABA⁺, gamma-aminobutyric acid plus macromolecules; Glx, glutamate plus glutamine; HC, healthy control; HSI, Hypersomnolence Severity Index; IH, idiopathic hypersomnia; IQ, intelligence quotient; mI, myo-inositol; mPFC, medial prefrontal cortex; MSLT, Multiple Sleep Latency Test; NT1, narcolepsy type 1; NT2, narcolepsy type 2; PCC, posterior cingulate cortex; PSQI, Pittsburgh Sleep Quality Index; SD, partially sleep-deprived; tCho, total choline; tNAA, total N-acetylaspartate*.

**Table 2.**
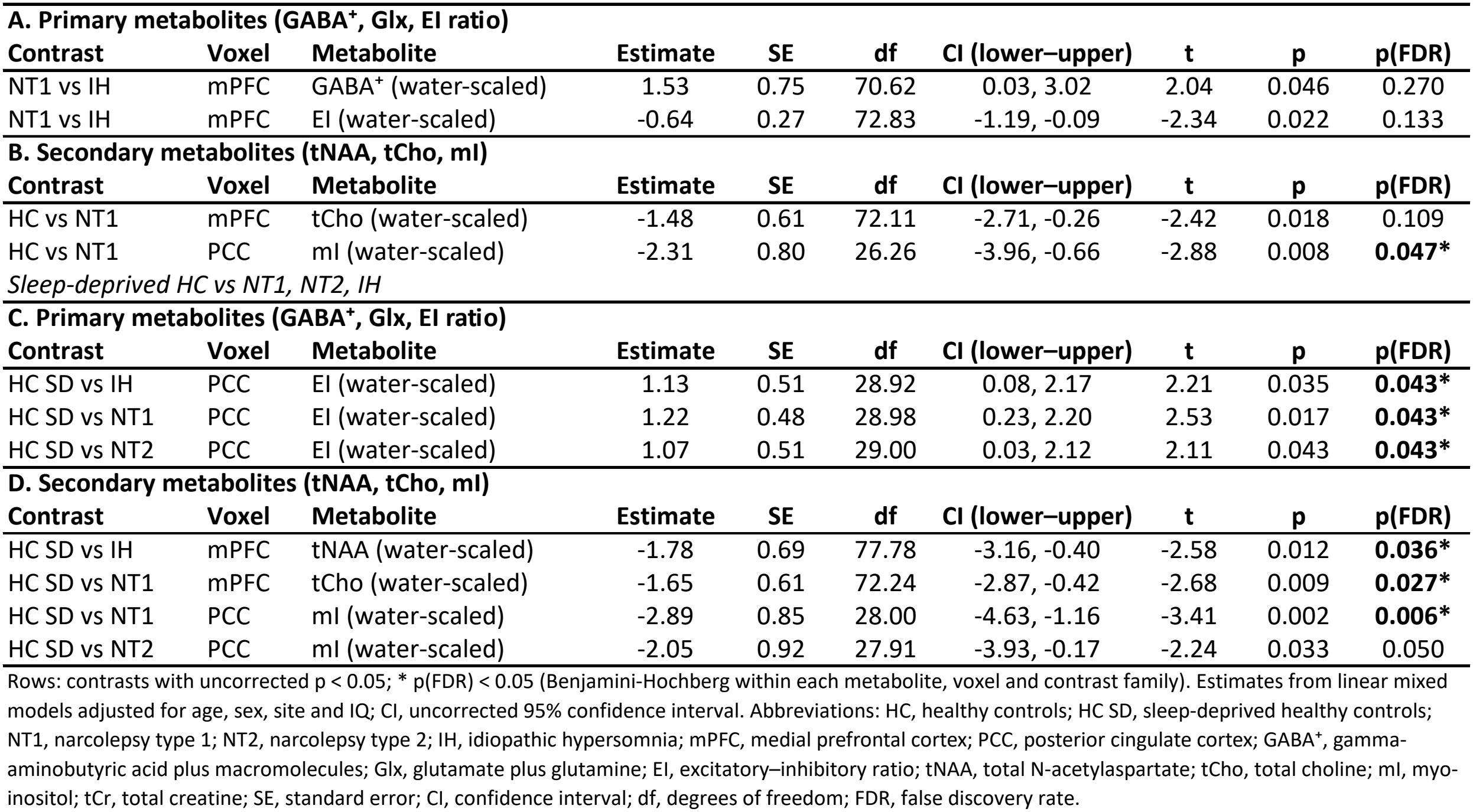
Group differences in water-scaled metabolite levels across hypersomnolence disorders and healthy controls. Well-rested HC vs NT1, NT2, IH, and between-patient contrasts.

| **A. Primary metabolites (GABA<sup>+</sup>, Glx, EI ratio)** |  |  |  |  |  |  |  |  |  |
| **Contrast** | **Voxel** | **Metabolite** | **Estimate** | **SE** | **df** | **CI (lower–upper)** | **t** | **p** | **p(FDR)** |
|---|---|---|---|---|---|---|---|---|---|
| NT1 vs IH | mPFC | GABA<sup>+</sup> (water-scaled) | 1.53 | 0.75 | 70.62 | 0.03, 3.02 | 2.04 | 0.046 | 0.270 |
| NT1 vs IH | mPFC | EI (water-scaled) | -0.64 | 0.27 | 72.83 | -1.19, -0.09 | -2.34 | 0.022 | 0.133 |
| **B. Secondary metabolites (tNAA, tCho, mI)** |  |  |  |  |  |  |  |  |  |
| **Contrast** | **Voxel** | **Metabolite** | **Estimate** | **SE** | **df** | **CI (lower–upper)** | **t** | **p** | **p(FDR)** |
| HC vs NT1 | mPFC | tCho (water-scaled) | -1.48 | 0.61 | 72.11 | -2.71, -0.26 | -2.42 | 0.018 | 0.109 |
| HC vs NT1 | PCC | mI (water-scaled) | -2.31 | 0.80 | 26.26 | -3.96, -0.66 | -2.88 | 0.008 | **0.047\*** |
| *Sleep-deprived HC vs NT1, NT2, IH* |  |  |  |  |  |  |  |  |  |
| **C. Primary metabolites (GABA<sup>+</sup>, Glx, EI ratio)** |  |  |  |  |  |  |  |  |  |
| **Contrast** | **Voxel** | **Metabolite** | **Estimate** | **SE** | **df** | **CI (lower–upper)** | **t** | **p** | **p(FDR)** |
| HC SD vs IH | PCC | EI (water-scaled) | 1.13 | 0.51 | 28.92 | 0.08, 2.17 | 2.21 | 0.035 | **0.043\*** |
| HC SD vs NT1 | PCC | EI (water-scaled) | 1.22 | 0.48 | 28.98 | 0.23, 2.20 | 2.53 | 0.017 | **0.043\*** |
| HC SD vs NT2 | PCC | EI (water-scaled) | 1.07 | 0.51 | 29.00 | 0.03, 2.12 | 2.11 | 0.043 | **0.043\*** |
| **D. Secondary metabolites (tNAA, tCho, mI)** |  |  |  |  |  |  |  |  |  |
| **Contrast** | **Voxel** | **Metabolite** | **Estimate** | **SE** | **df** | **CI (lower–upper)** | **t** | **p** | **p(FDR)** |
| HC SD vs IH | mPFC | tNAA (water-scaled) | -1.78 | 0.69 | 77.78 | -3.16, -0.40 | -2.58 | 0.012 | **0.036\*** |
| HC SD vs NT1 | mPFC | tCho (water-scaled) | -1.65 | 0.61 | 72.24 | -2.87, -0.42 | -2.68 | 0.009 | **0.027\*** |
| HC SD vs NT1 | PCC | mI (water-scaled) | -2.89 | 0.85 | 28.00 | -4.63, -1.16 | -3.41 | 0.002 | **0.006\*** |
| HC SD vs NT2 | PCC | mI (water-scaled) | -2.05 | 0.92 | 27.91 | -3.93, -0.17 | -2.24 | 0.033 | 0.050 |

Rows: contrasts with uncorrected p < 0.05; \* p(FDR) < 0.05 (Benjamini-Hochberg within each metabolite, voxel and contrast family). Estimates from linear mixed models adjusted for age, sex, site and IQ; CI, uncorrected 95% confidence interval. Abbreviations: HC, healthy controls; HC SD, sleep-deprived healthy controls; NT1, narcolepsy type 1; NT2, narcolepsy type 2; IH, idiopathic hypersomnia; mPFC, medial prefrontal cortex; PCC, posterior cingulate cortex; GABA<sup>+</sup>, gamma-aminobutyric acid plus macromolecules; Glx, glutamate plus glutamine; EI, excitatory–inhibitory ratio; tNAA, total N-acetylaspartate; tCho, total choline; mI, myo-inositol; tCr, total creatine; SE, standard error; CI, confidence interval; df, degrees of freedom; FDR, false discovery rate.

For the secondary metabolites, NT1 showed higher myo-inositol in the PCC than rested HC (Δ=2.31, SE=0.80, t=2.88, p=0.008, p_FDR_=0.047). Total choline was higher in NT1 than rested HC in the mPFC, but did not survive correction (Δ=1.48, SE=0.61, t=2.42, p=0.018, p_FDR_=0.11). No differences in tNAA were observed between rested HC and any of the CDH groups, and no other metabolite differences were observed between NT2, IH, and rested HC (Table 2).

#### 3.3.2. Partially sleep-deprived healthy controls versus CDH participants

In the PCC, the EI ratio was higher in partially sleep-deprived HC than in NT1 (Δ=1.22, SE=0.48, t=2.53, p=0.017, p_FDR_=0.043), IH (Δ=1.13, SE=0.51, t=2.21, p=0.035, p_FDR_=0.043), and NT2 (Δ=1.07, SE=0.51, t=2.12, p=0.043, p_FDR_=0.043) (Table 2).

For the secondary metabolites of interest, partially sleep-deprived HC showed lower total tNAA compared with IH (Δ=-1.78, SE=0.69, t=-2.58, p=0.012, p_FDR_=0.036) and lower total choline relative to NT1 (Δ=-1.65, SE=0.61, t=-2.68, p=0.009, p_FDR_=0.027) in the mPFC. In the PCC, mI was lower in partially sleep-deprived controls compared with NT1 (Δ=-2.89, SE=0.85, t=-3.41, p=0.002, p_FDR_=0.006) (Table 2).

#### 3.3.3. Well-rested versus partially sleep-deprived healthy controls

No significant differences were observed between well-rested and partially sleep-deprived HC for any metabolite, in either the mPFC or PCC.

### 3.4. Relationship between neurometabolite and clinical measures

#### 3.4.1. GABA⁺, Glx and excitatory-inhibitory ratio

Across all patients with CDH combined, in the mPFC, GABA⁺ concentrations correlated negatively with mean MSLT sleep latency (r=−0.27, p=0.059, p_FDR_=0.28) and the EI ratio correlated positively with MSLT sleep latency (r=0.32, p=0.031, p_FDR_=0.16). However, none of these associations survived correction for multiple comparisons within the metabolite × voxel family (Table 3, Figure 2).

**Table 3.**
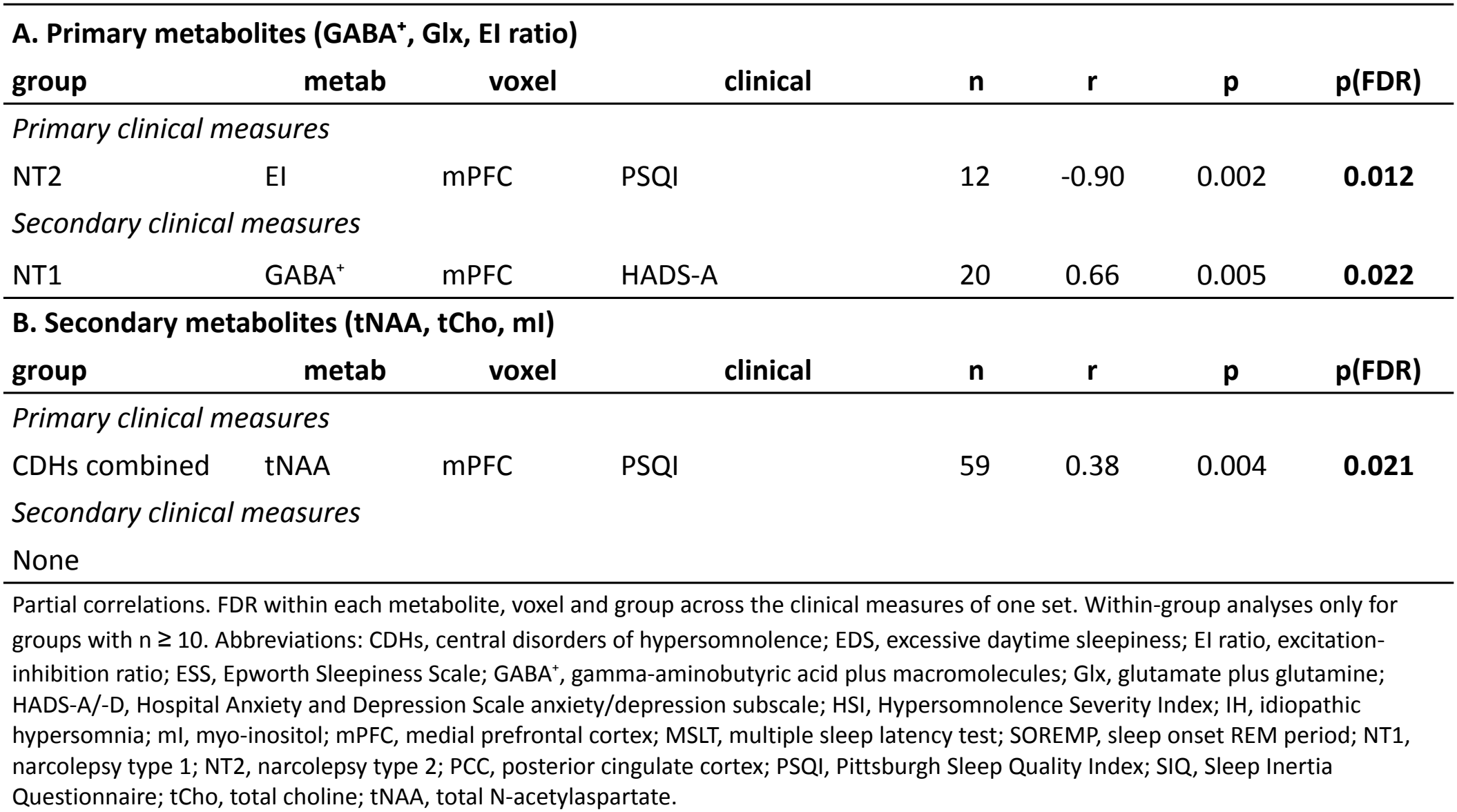
FDR significant correlations between metabolites and clinical measures.

| **A. Primary metabolites (GABA<sup>+</sup>, Glx, EI ratio)** |  |  |  |  |  |  |  |
| **group** | **metab** | **voxel** | **clinical** | **n** | **r** | **p** | **p(FDR)** |
|---|---|---|---|---|---|---|---|
| *Primary clinical measures* |  |  |  |  |  |  |  |
| NT2 | EI | mPFC | PSQI | 12 | -0.90 | 0.002 | **0.012** |
| *Secondary clinical measures* |  |  |  |  |  |  |  |
| NT1 | GABA<sup>+</sup> | mPFC | HADS-A | 20 | 0.66 | 0.005 | **0.022** |
| **B. Secondary metabolites (tNAA, tCho, mI)** |  |  |  |  |  |  |  |
| **group** | **metab** | **voxel** | **clinical** | **n** | **r** | **p** | **p(FDR)** |
| *Primary clinical measures* |  |  |  |  |  |  |  |
| CDHs combined | tNAA | mPFC | PSQI | 59 | 0.38 | 0.004 | **0.021** |
| *Secondary clinical measures* |  |  |  |  |  |  |  |
| None |  |  |  |  |  |  |  |

Partial correlations. FDR within each metabolite, voxel and group across the clinical measures of one set. Within-group analyses only for groups with n ≥ 10. Abbreviations: CDHs, central disorders of hypersomnolence; EDS, excessive daytime sleepiness; EI ratio, excitation-inhibition ratio; ESS, Epworth Sleepiness Scale; GABA^+^, gamma-aminobutyric acid plus macromolecules; Glx, glutamate plus glutamine; HADS-A/-D, Hospital Anxiety and Depression Scale anxiety/depression subscale; HSI, Hypersomnolence Severity Index; IH, idiopathic hypersomnia; mI, myo-inositol; mPFC, medial prefrontal cortex; MSLT, multiple sleep latency test; SOREMP, sleep onset REM period; NT1, narcolepsy type 1; NT2, narcolepsy type 2; PCC, posterior cingulate cortex; PSQI, Pittsburgh Sleep Quality Index; SIQ, Sleep Inertia Questionnaire; tCho, total choline; tNAA, total N-acetylaspartate.

In NT2, a negative correlation was observed between mPFC EI ratio and PSQI scores (r=-0.90, p=0.002, p_FDR_=0.012). mPFC Glx correlated negatively with HSI, but this did not survive correction (r=-0.74, p=0.037, p_FDR_=0.18) (Table 3, Figure 3A). In IH, PCC GABA+, Glx, and the EI ratio were associated with EDS duration, but none survived correction (Figure 3B), with the exception of a marginally significant positive correlation between GABA+ and EDS duration (r=0.89, p=0.017, p_FDR_=0.052). Glx showed the same pattern (r=0.85, p=0.030, p_FDR_=0.091). The EI ratio correlated negatively with EDS duration (r=-0.85, p=0.034, p_FDR_=0.10).

**Figure 3.**
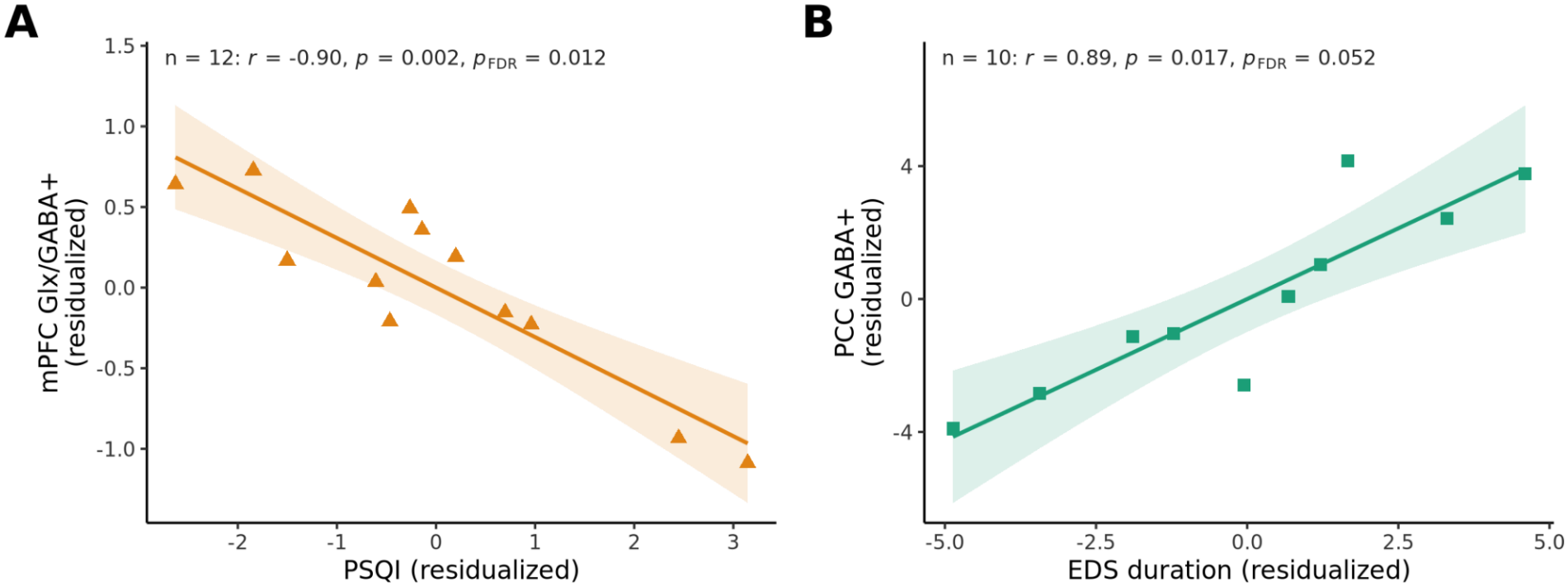
Subgroup-specific clinical associations. Panels show adjusted partial correlations stratified by diagnostic group. A (mPFC, NT2): A lower EI ratio was associated with poorer sleep quality (PSQI). B (PCC, IH): Higher GABA⁺ was associated with longer EDS duration (not significant after FDR correction). Statistics in each panel: n, partial r, uncorrected p and FDR-corrected p. *Abbreviations: CDH, central disorders of hypersomnolence; EDS, excessive daytime sleepiness; EI ratio, excitatory–inhibitory ratio; FDR, false discovery rate; GABA⁺, gamma-aminobutyric acid plus macromolecules; Glx, glutamate plus glutamine; HC, healthy control; IH, idiopathic hypersomnia; mI, myo-inositol; mPFC, medial prefrontal cortex; MSLT, Multiple Sleep Latency Test; NT1, narcolepsy type 1; NT2, narcolepsy type 2; PCC, posterior cingulate cortex; PSQI, Pittsburgh Sleep Quality Index; SD, partially sleep-deprived; tCho, total choline; tNAA, total N-acetylaspartate*.

#### 3.4.2. tNAA, choline and myo-inositol

Across all patients with CDH combined, higher mPFC tNAA correlated with higher PSQI scores (r=0.38, p=0.004, p_FDR_=0.021), whereas the correlation between mPFC tCho and HSI did not survive correction (r=0.30, p=0.030, p_FDR_=0.15). In the PCC, the correlation between higher tCho and longer MSLT latency (r=0.58, p=0.011, p_FDR_=0.057) and the negative correlation between PCC mI and ESS did not survive correction (r=-0.42, p=0.050, p_FDR_=0.25) (Table 3, Figure 2B).

Within NT2 and IH, associations of mPFC mI (NT2) and PCC mI and tCho (IH) with EDS duration, ESS and HSI did not survive correction (all p_FDR_≥0.056).

### 3.5. Exploratory analyses

#### 3.5.1. Exploratory clinical–metabolite associations

Across the combined CDH cohort, no associations between metabolites and exploratory clinical variables survived FDR correction. At the subgroup level, one effect survived correction: in NT1, higher mPFC GABA⁺ was associated with greater anxiety (HADS-A: r=0.66, p=0.005, p_FDR_=0.022) (Table 3). Associations of mPFC Glx with MSLT SOREMPs in NT1 (r=-0.63, p=0.017, p_FDR_=0.067) and with the SIQ in NT2 (r=-0.70, p=0.055, p_FDR_=0.22), and of PCC tCho with HADS anxiety in IH (r=0.83, p=0.042, p_FDR_=0.13), did not survive correction.

#### 3.5.2. Covariate-adjusted discrimination

After adjustment for age, sex, site and IQ, no metabolite significantly discriminated between patient groups (Table 4). Adjusted AUCs ranged from 0.50 to 0.77: the highest values with marginally significant effects were found for PCC tCho and tNAA in NT2 versus IH (AUC=0.77, p=0.073, and AUC=0.71, p=0.15; both higher in IH; 7 NT2 and 10 IH participants) and for mPFC mI in NT1 versus NT2 (AUC=0.70, higher in NT2, p=0.066). Against well-rested HC, the highest value was found for PCC mI in NT1 (AUC=0.86, p=0.020; Supplementary Table S4), in line with the group difference in PCC mI (Table 2).

**Table 4.**
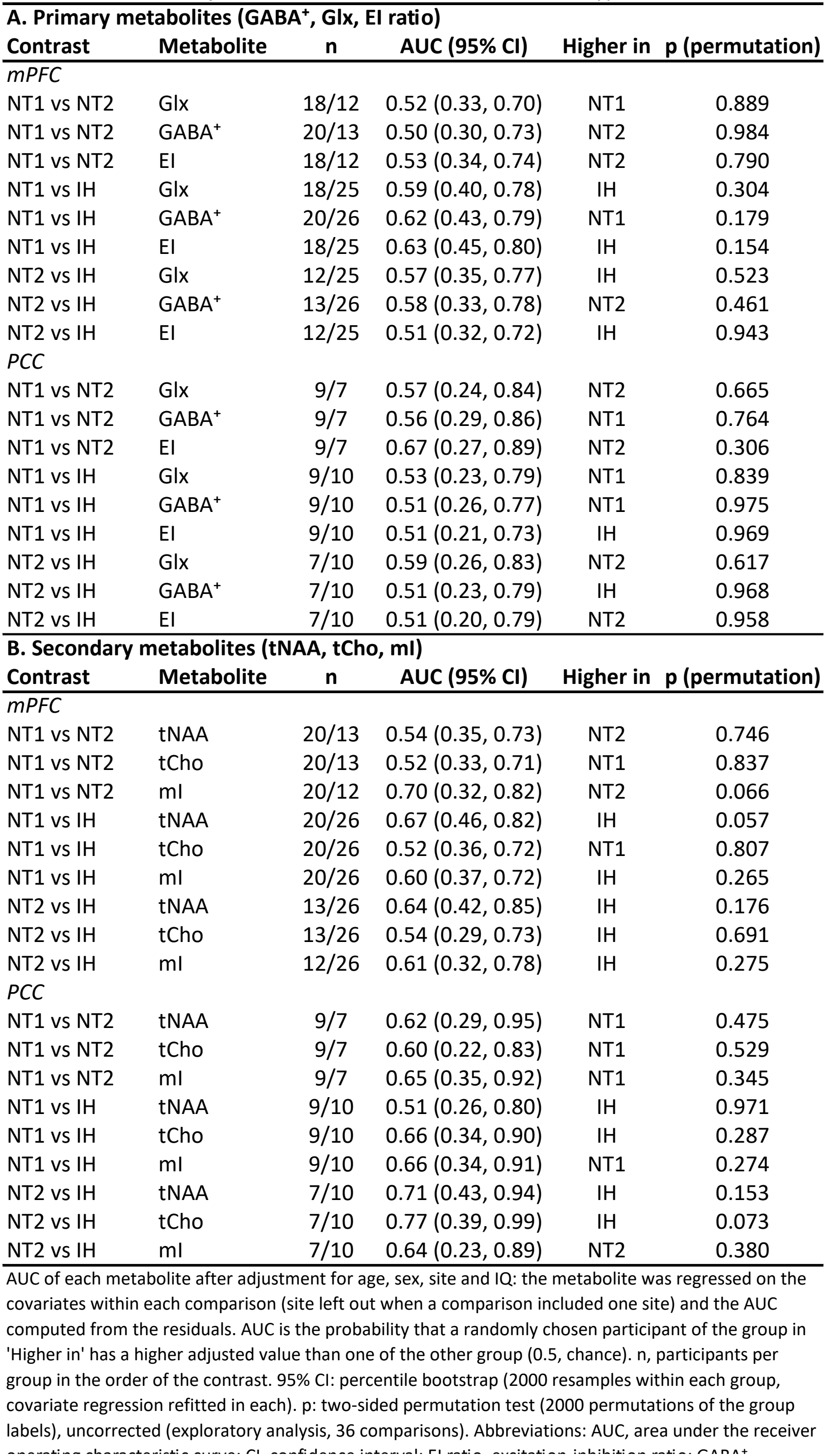
Covariate-adjusted discrimination between CDH subtypes.

| **A. Primary metabolites (GABA<sup>+</sup>, Glx, EI ratio)** |  |  |  |  |  |
| **Contrast** | **Metabolite** | **n** | **AUC (95% CI)** | **Higher in** | **p (permutation)** |
|---|---|---|---|---|---|
| *mPFC* |  |  |  |  |  |
| NT1 vs NT2 | Glx | 18/12 | 0.52 (0.33, 0.70) | NT1 | 0.889 |
| NT1 vs NT2 | GABA<sup>+</sup> | 20/13 | 0.50 (0.30, 0.73) | NT2 | 0.984 |
| NT1 vs NT2 | EI | 18/12 | 0.53 (0.34, 0.74) | NT2 | 0.790 |
| NT1 vs IH | Glx | 18/25 | 0.59 (0.40, 0.78) | IH | 0.304 |
| NT1 vs IH | GABA<sup>+</sup> | 20/26 | 0.62 (0.43, 0.79) | NT1 | 0.179 |
| NT1 vs IH | EI | 18/25 | 0.63 (0.45, 0.80) | IH | 0.154 |
| NT2 vs IH | Glx | 12/25 | 0.57 (0.35, 0.77) | IH | 0.523 |
| NT2 vs IH | GABA<sup>+</sup> | 13/26 | 0.58 (0.33, 0.78) | NT2 | 0.461 |
| NT2 vs IH | EI | 12/25 | 0.51 (0.32, 0.72) | IH | 0.943 |
| *PCC* |  |  |  |  |  |
| NT1 vs NT2 | Glx | 9/7 | 0.57 (0.24, 0.84) | NT2 | 0.665 |
| NT1 vs NT2 | GABA<sup>+</sup> | 9/7 | 0.56 (0.29, 0.86) | NT1 | 0.764 |
| NT1 vs NT2 | EI | 9/7 | 0.67 (0.27, 0.89) | NT2 | 0.306 |
| NT1 vs IH | Glx | 9/10 | 0.53 (0.23, 0.79) | NT1 | 0.839 |
| NT1 vs IH | GABA<sup>+</sup> | 9/10 | 0.51 (0.26, 0.77) | NT1 | 0.975 |
| NT1 vs IH | EI | 9/10 | 0.51 (0.21, 0.73) | IH | 0.969 |
| NT2 vs IH | Glx | 7/10 | 0.59 (0.26, 0.83) | NT2 | 0.617 |
| NT2 vs IH | GABA<sup>+</sup> | 7/10 | 0.51 (0.23, 0.79) | IH | 0.968 |
| NT2 vs IH | EI | 7/10 | 0.51 (0.20, 0.79) | NT2 | 0.958 |
| **B. Secondary metabolites (tNAA, tCho, mI)** |  |  |  |  |  |
| **Contrast** | **Metabolite** | **n** | **AUC (95% CI)** | **Higher in** | **p (permutation)** |
| *mPFC* |  |  |  |  |  |
| NT1 vs NT2 | tNAA | 20/13 | 0.54 (0.35, 0.73) | NT2 | 0.746 |
| NT1 vs NT2 | tCho | 20/13 | 0.52 (0.33, 0.71) | NT1 | 0.837 |
| NT1 vs NT2 | mI | 20/12 | 0.70 (0.32, 0.82) | NT2 | 0.066 |
| NT1 vs IH | tNAA | 20/26 | 0.67 (0.46, 0.82) | IH | 0.057 |
| NT1 vs IH | tCho | 20/26 | 0.52 (0.36, 0.72) | NT1 | 0.807 |
| NT1 vs IH | mI | 20/26 | 0.60 (0.37, 0.72) | IH | 0.265 |
| NT2 vs IH | tNAA | 13/26 | 0.64 (0.42, 0.85) | IH | 0.176 |
| NT2 vs IH | tCho | 13/26 | 0.54 (0.29, 0.73) | IH | 0.691 |
| NT2 vs IH | mI | 12/26 | 0.61 (0.32, 0.78) | IH | 0.275 |
| *PCC* |  |  |  |  |  |
| NT1 vs NT2 | tNAA | 9/7 | 0.62 (0.29, 0.95) | NT1 | 0.475 |
| NT1 vs NT2 | tCho | 9/7 | 0.60 (0.22, 0.83) | NT1 | 0.529 |
| NT1 vs NT2 | mI | 9/7 | 0.65 (0.35, 0.92) | NT1 | 0.345 |
| NT1 vs IH | tNAA | 9/10 | 0.51 (0.26, 0.80) | IH | 0.971 |
| NT1 vs IH | tCho | 9/10 | 0.66 (0.34, 0.90) | IH | 0.287 |
| NT1 vs IH | mI | 9/10 | 0.66 (0.34, 0.91) | NT1 | 0.274 |
| NT2 vs IH | tNAA | 7/10 | 0.71 (0.43, 0.94) | IH | 0.153 |
| NT2 vs IH | tCho | 7/10 | 0.77 (0.39, 0.99) | IH | 0.073 |
| NT2 vs IH | mI | 7/10 | 0.64 (0.23, 0.89) | NT2 | 0.380 |

AUC of each metabolite after adjustment for age, sex, site and IQ: the metabolite was regressed on the covariates within each comparison (site left out when a comparison included one site) and the AUC computed from the residuals. AUC is the probability that a randomly chosen participant of the group in 'Higher in' has a higher adjusted value than one of the other group (0.5, chance). n, participants per group in the order of the contrast. 95% CI: percentile bootstrap (2000 resamples within each group, covariate regression refitted in each). p: two-sided permutation test (2000 permutations of the group labels), uncorrected (exploratory analysis, 36 comparisons). Abbreviations: AUC, area under the receiver [illegible]

## 4. Discussion

We examined whether neurometabolites in the mPFC and PCC differed between individuals with CDH and HCs, related to symptom burden, and supported subtype differentiation. GABA+ and Glx reflect the main inhibitory and excitatory neurotransmitter pools, whereas tNAA, tCho and mI are commonly interpreted as markers of neuronal integrity, membrane turnover and glial activity. Cortical GABA+ and the EI ratio did not differ between any CDH subtype and well-rested HCs, which argues against a concentration-level increase in inhibition in these disorders. NT1 showed higher PCC mI than rested controls. Across CDH, higher mPFC tNAA was associated with poorer sleep quality, and within NT2 a lower mPFC EI ratio was associated with poorer sleep quality. In IH, PCC metabolite levels tended to increase with illness duration. Subtype discrimination was highest for NT1 versus NT2 in the mPFC and for NT2 versus IH in the PCC, although no comparison was significant.

The absence of differences in GABA levels between HC and CDH subtypes is not in line with two previous studies, which observed increased GABA during wake^18^ and a shift toward inhibition during N2 sleep^19^ in NT1 compared to healthy controls. NT1 showed higher GABA+ and a lower EI ratio than IH before correction, but these differences did not survive FDR correction. We found no GABA+ differences with MRS, but this does not rule out altered GABAergic transmission. Our GABA+ signal reflects mainly the intracellular pool, and MRS measures overall concentration rather than transmission or receptor sensitivity^57^. Signaling could instead be altered through receptor-level potentiation^20^, which could still strengthen the downstream inhibitory effect despite unchanged GABA concentration, although this has not been replicated^22^.

Relative to rested controls, the only group difference was higher PCC mI in NT1. mI is regarded as a glial marker, elevated in neuroinflammation and gliosis, but it is nonspecific and altered across many conditions^14^. Given the autoimmune etiology of NT1, higher mI could reflect increased glial or immune activity. The evidence for such processes in NT1, however, points to the hypothalamus and not the PCC. Gliosis has been described in the hypothalamic regions where hypocretin neurons are located^58^, and recent work suggests that hypothalamic inflammation may silence hypocretin expression epigenetically, rather than through cell death^59^. In vivo, a recent study found no increase in microglial density in NT1^60^, and mI has been reported lower rather than higher in the amygdala in narcolepsy^23^. The PCC is nonetheless implicated in NT1 more broadly^5,8^, so the elevation may reflect regional glial or metabolic change rather than inflammation, although its basis remains unclear.

In NT2, a lower mPFC EI ratio was associated with poorer sleep quality. This fits the wider imaging literature, in which NT2 shows fewer structural and functional-connectivity differences than NT1^5^ and milder frontal hypometabolism, though still different from controls^11^. Our results extend this to neurochemistry. NT2 did not differ from controls on average, but mPFC metabolite levels varied with symptom burden within the group. Because this association involves current symptoms, it may reflect state-dependent variation rather than a stable trait-like alteration.

In IH, metabolite levels in the PCC tended to change with illness duration. IH did not differ from controls on average, but longer EDS duration was associated with higher PCC GABA+, Glx and mI and a lower EI ratio, although none of these associations survived correction. Because GABA and glutamate are metabolically linked, this likely reflects a broader metabolic change rather than a shift toward inhibition, as the EI ratio is only an indirect measure of excitation-inhibition balance^61^. The increase in GABA+ and Glx with longer illness complements earlier reports of posterior DMN changes in IH, including greater precuneus cortical thickness^13^.

We expected partial sleep deprivation to reduce GABA+ and Glx in healthy controls, but neither changed in the mPFC, where 17 sleep-deprived controls contributed usable spectra. In the PCC only four controls contributed, making it hard to draw a conclusion from the higher EI ratio these individuals showed relative to every patient group. The extent to which these metabolites respond to acute sleep loss remains unclear from the prior literature. Excitability increases with extended wakefulness across methods, both electrophysiologically^62^ and as upregulated mGluR5 availability^63,64^. Spectroscopy, however, is less consistent as Glx elevated only subcortically following sleep deprivation^64^, while Glx levels in the prefrontal cortex dropped following enforced wakefulness^26^. Besides, GABA levels are observed to be lower in habitually short sleepers^25^. Part of this inconsistency may be a chronobiological effect. Glx tracks the sleep-wake cycle, rising across waking and falling in sleep, and the same concentration can reflect different states depending on its trajectory in the sleep-wake cycle^26^. It is possible that single-timepoint spectroscopy like ours may miss cyclic dynamics or interactions between Glx and GABA+ and could explain why we saw no clear difference between sleep-deprived and rested controls, particularly given our milder partial-deprivation paradigm relative to the acute-deprivation studies above.

None of the metabolites reliably distinguished between the patient groups. After adjustment for demographic characteristics, no AUC was significant, consistent with the absence of group differences. The highest values were found for mPFC mI in NT1 versus NT2 and PCC tCho and tNAA in NT2 versus IH, with marginally significant effects, awaiting further replication. Biomarker identification beyond altered hypocretin levels has proven difficult, and the diagnostic labels may themselves be part of the limit. In the largest data-driven study of CDH, formally diagnosed NT2 and IH patients spread evenly across clusters rather than forming distinct groups^65^, and a review of machine learning in CDH reached the same conclusion, that rigid diagnostic labels, not the models, might be the main obstacle^66^. Two of the three highest AUCs were observed for NT2 versus IH, the distinction that clinical criteria separate least reliably. This makes it a worthwhile target for larger studies, as it is where a neurochemical marker would add most.

The strengths of this study include harmonized multicenter MEGA-PRESS acquisition^42,43^, quality control following MRSinMRS standards^52^, and well-screened, medication-controlled groups. It provides the first edited-MRS data in NT2 and IH, followed a preregistered analysis plan, and reports both water-scaled and creatine-referenced results. The design compared all three CDH subtypes directly with each other and with healthy controls in both a rested and a sleep-deprived state, a step beyond earlier MRS work that largely focussed on comparing NT1 with rested controls. This lets us both position NT1 against the hypersomnolence disorders that lack hypocretin deficiency and separate disorder-related from state-dependent effects^5^.

This study also has limitations. Despite one of the largest MRS samples in central disorders of hypersomnolence, individual subgroups were limited, particularly in the PCC and the sleep-deprived arm, so the within-subgroup correlations are based on ten to twelve participants and should be interpreted with caution. The cross-sectional design also limits the chronicity findings in IH, since longer illness duration was compared across individuals rather than followed within them. Several limitations relate to the MRS measurements themselves. CSF fraction differed between groups in the mPFC voxel, but all values were corrected for voxel-specific tissue fractions, so this is unlikely to explain our findings. Excluding values that deviated by more than 3.5 robust standard deviations from the median did not change the group comparisons, but the associations of the mPFC EI ratio with sleep quality in NT2 and of mPFC GABA+ with anxiety in NT1 depended on single participants. Water-scaled and creatine-referenced results converged for the within-group associations, whereas several group contrasts and exploratory associations, particularly for tCho and tNAA, depended on the referencing scheme (Supplementary Material). Finally, site and vendor differences are a known concern in multicenter MRS^50,51^. We used a vendor-harmonized MEGA-PRESS protocol at both sites and modelled site as a covariate, but residual site variance likely remains.

Given these limitations, we propose future directions for the field. Resolving whether the absent group-level effects reflect a true null or effects too small to detect here requires substantially larger samples than any single centre can recruit in these disorders. This calls for multisite collaboration with harmonization of site and vendor variance^50,51,67^, for which the ENIGMA Brain Injury MRS working group offers an established model for multisite spectroscopy^49,68^ and, for hypersomnolence specifically, the recently formed Neuroimaging Consortium in Hypersomnolence (NICHY) could form the basis for such an approach^69^, with the present two-site study showing that harmonized multicenter acquisition in this population is feasible for spectroscopy. In parallel, the receptor-level hypothesis, which remains contested^20,22^, should be tested directly, for example by imaging GABA-A receptor availability with flumazenil PET or by combining MRS with a GABA-A antagonist challenge. Longitudinal designs, ideally with medication-naive or treatment-stratified samples, will be needed to address chronicity in IH. Finally, functional MRS or acquisition timed to the sleep-wake cycle could test whether the signal lies in metabolite dynamics rather than static concentration^26^.

In conclusion, cortical GABA+ was not elevated in any CDH subtype, which argues against a concentration-level increase in GABAergic tone across the hypersomnolence disorders. If GABAergic signalling is altered in CDH, our data suggest that this lies at the receptor level, which MRS cannot assess but which can now be tested directly. Cortical neurochemistry instead varied with symptom burden, mainly in the mPFC, and subtype discrimination was highest for mPFC metabolites in NT1 versus NT2 and PCC metabolites in NT2 versus IH. Cortical MRS does not yet offer a reliable diagnostic marker for CDH, but these regional patterns may help characterize the subtypes, particularly NT2 and IH, where the current categories are least stable. Larger longitudinal multicenter studies are needed to test whether they replicate and can inform patient care.

## 5. Acknowledgments

We thank Neelam Habiboellah, Maja Yakhia, Michiel van der Zwan, Suzanne van Es, Noa IJdo, Ralph Wientjens, Owen Skoda, Maria Laghdir, Emilie McGuire, Zara Duquette, and Anabel Stracke for data collection; Anabel Stracke for data analysis; Keetje Voogd for clinical data organization; Elinah Mozhentiy and Elizaveta Frolova for technical and coordinator support; and Julien Cohen-Addad, PhD (UNF CRIUGM) for sequence implementation.

## Data Availability

All data produced in the present study are available upon reasonable request to the authors

