## Supplemental_materials for "GABA, Glx and Related Neurometabolites in Narcolepsy and Idiopathic Hypersomnia: A Harmonized Spectroscopy Study"

### 1. Supplementary materials

#### 1.1. Supplementary materials and methods

##### 1.1.1. Deviations from the preregistration

The analysis was preregistered on OSF (https://osf.io/83vqt/). The main deviation was the statistical model; the remaining changes are minor and are listed for completeness. Confirmatory group comparisons follow the registered design, and all clinical and diagnostic analyses are exploratory.

*Statistical model*

The preregistration specified ANCOVA with Bonferroni-corrected post-hoc tests. We used linear mixed-effects models instead. The design includes repeated rested and sleep-deprived sessions in healthy controls, which ANCOVA cannot accommodate; the mixed model adds a random intercept per participant and a diagnosis-by-condition interaction that directly tests whether disorder-related differences diverge from the state-dependent effects of sleep restriction. The registered hypotheses are unchanged.

*Multiple-comparison correction*

Consistent with the mixed-model framework, we applied FDR correction (Benjamini-Hochberg) within predefined metabolite-by-voxel contrast families throughout, rather than Bonferroni for the group comparisons and FDR for the associations as originally split. Uncorrected and corrected p values are reported for every test.

*Covariates*

We used age, sex, site, and estimated verbal IQ, rather than age, sex, and education level. Site was added for the multicentre design; NART-estimated verbal IQ replaced education as a more direct index of the cognitive confound and was available for all participants.

#### 1.2. Supplementary results

##### 1.2.1. Group comparisons (tCr-scaled)

Because the EI ratio is Glx divided by GABA+, the referencing factor cancels and water-scaled and tCr-scaled EI results are numerically identical. EI is therefore reported in the main text only and is not repeated below.

###### 1.2.1.1. Well-rested controls versus patients

*Rested HC versus patients.* In the mPFC, GABA+/tCr was higher in NT1 than IH ($\Delta=0.15$, $SE=0.07$, $t=2.20$, $p=0.031$) and tCho/tCr was higher in NT1 than IH ($\Delta=0.09$, $SE=0.04$, $t=2.14$, $p=0.036$). In the PCC, mI/tCr was elevated in NT1 relative to rested HC ($\Delta=0.13$, $SE=0.06$, $t=2.41$, $p=0.023$) and relative to IH ($\Delta=0.11$, $t=2.25$, $p=0.033$). Glx/tCr did not differ across groups in either voxel. None of these effects survived FDR correction ($p_{FDR}=0.099$ to $0.190$). The NT1 PCC mI elevation was directionally consistent with the water-scaled result but did not reach corrected significance under creatine referencing (water $p_{FDR}=0.047$, tCr $p_{FDR}=0.099$) (Table S3).

###### 1.2.1.2. Partially sleep-deprived healthy controls versus patients

In the mPFC, Glx/tCr was higher in sleep-deprived controls than NT1 ($\Delta=0.21$, $SE=0.08$, $t=2.59$, $p=0.012$, pFDR=0.035), a contrast that was not significant under water scaling ($t=1.50$, $p_{FDR}=0.413$). In the PCC, mI/tCr was lower in sleep-deprived controls than NT1 ($\Delta=-0.16$, $SE=0.06$, $t=-2.72$, $p=0.011$, $p_{FDR}=0.033$), consistent with the water-scaled finding. The mPFC tNAA difference with IH and the mPFC tCho difference with NT1 did not hold under creatine referencing ($p_{FDR}=0.941$ and 0.238). GABA+/tCr did not differ in either voxel (Table S3).

###### *1.2.1.3. Well-rested versus partially sleep-deprived healthy controls*

No significant differences were observed between well-rested and partially sleep-deprived HC for any metabolite, in either the mPFC or PCC.

##### 1.2.2. Relationship between neurometabolite and clinical measures (tCr-scaled)

Across all CDH patients, no association involving a primary metabolite survived FDR correction under either scheme. In the mPFC, Glx/tCr correlated positively with mean MSLT latency at the uncorrected level only ($r=0.31$, $p=0.035$), and GABA+/tCr negatively without reaching significance ($r=-0.22$, $p=0.13$), matching the direction of the water-scaled pattern. The water-scaled association of mPFC tNAA with sleep quality was not reproduced ($r=0.06$, $p_{FDR}=0.86$, versus $r=0.38$, $p_{FDR}=0.021$), and the PCC tCho association with MSLT latency did not survive correction under either scheme (tCr: $r=0.46$, $p_{FDR}=0.26$).

For secondary metabolites across all CDH patients, none of the tCr-normalized correlations across all CDH patients survived FDR correction. The strongest trend was observed for tCho/tCr in the PCC, which correlated positively with MSLT latency ($r=0.46$, $p=0.052$, $p_{FDR}=0.26$), consistent in direction with the water-scaled findings.

Within diagnostic groups, the tCr-scaled results followed the water-scaled findings for GABA+, Glx and mI in direction, without surviving correction. In IH, PCC GABA+/tCr, Glx/tCr and mI/tCr correlated positively with EDS duration ($r=0.86$, 0.85 and 0.82; $p_{FDR}=0.084$, 0.091 and 0.073), and PCC mI/tCr correlated negatively with ESS ($r=-0.81$, $p_{FDR}=0.073$). In NT2, mPFC Glx/tCr correlated negatively with hypersomnolence severity ($r=-0.73$, $p_{FDR}=0.21$), and mPFC mI/tCr with EDS duration ($r=-0.74$, $p_{FDR}=0.17$) and severity ($r=0.67$, $p_{FDR}=0.17$). The EI ratio, and therefore its association with sleep quality in NT2, is identical under both schemes. Associations involving tCho and tNAA were less stable. The IH PCC tCho association with EDS duration was not reproduced ($p_{FDR}=0.66$), whereas mPFC tNAA/tCr in NT2 correlated strongly with EDS duration ($r=0.92$, $p_{FDR}=0.006$) where the water-scaled association was absent ($r=0.24$, $p_{FDR}=0.90$).

##### 1.2.3. Exploratory analyses (tCr-scaled)

###### 1.2.3.1. Exploratory clinical–metabolite associations

Agreement between schemes was poorest for the exploratory associations. The NT1 mPFC GABA+ association with anxiety was not reproduced ($r=0.26$, $p_{FDR}=0.43$, versus $r=0.66$,

$p_{FDR}=0.022$). The NT1 Glx association with SOREMP count and the NT2 Glx association with sleep inertia did not survive correction under either scheme (tCr: $p_{FDR}=0.21$ and 0.44). Conversely, mPFC Glx/tCr in IH correlated with SOREMP count ($r=-0.60$, $p_{FDR}=0.041$) where the water-scaled association did not survive ($p_{FDR}=0.28$). In IH, PCC tCho/tCr correlated with anxiety ($r=0.98$, $p_{FDR}=0.001$, versus $r=0.83$, $p_{FDR}=0.13$ water-scaled).

###### 1.2.3.2. Covariate-adjusted discrimination

Covariate-adjusted discrimination (Table 4 and Table S4) was assessed for the water-scaled values only.

##### 1.2.4. Summary

Agreement between referencing schemes was reasonable in direction for the within-group associations of GABA+, Glx and mI with primary clinical measures, but few associations survived correction under either scheme. Group contrasts and exploratory associations were less stable, particularly for tCho and tNAA, and should be interpreted accordingly.

#### Supplementary Table S1. MRSinMRS checklist

*Minimum reporting standards for in vivo magnetic resonance spectroscopy (Lin et al., 2021).*

| Site (Name or Number) | Site 1: Amsterdam | Site 2: Montreal |
| --- | --- | --- |
| **1. Hardware** | | |
| a. Field strength [T] | 3 T | 2.89 T (nominal 3 T) |
| b. Manufacturer | Philips | Siemens |
| c. Model (software version if available) | Philips Ingenia 3.0T CX (software release R5.7.1) | MAGNETOM Prisma_fit (VE11C, syngo MR E11) |
| d. RF coils: nuclei (transmit/receive), number of channels, type, body part | 1H 32-channel receive head coil, dual-transmit body RF transmission | 1H 32-channel head coil, head anterior and posterior array elements |
| e. Additional hardware | N/A | N/A |
| **2. Acquisition** | | |
| a. Pulse sequence | MEGA-PRESS (editing pulses at 1.9 and 7.5 ppm) | MEGA-PRESS (editing pulses at 1.9 and 7.5 ppm) |
| b. Volume of Interest (VOI) locations | Medial prefrontal cortex (mPFC); posterior cingulate cortex (PCC) | Medial prefrontal cortex (mPFC); posterior cingulate cortex (PCC) |
| c. Nominal VOI size [cm3, mm3] | 30 x 30 x 30 mm3 | 30 x 30 x 30 mm3 |
| d. Repetition Time (TR), Echo Time (TE) [ms, s] | TR 2000 ms, TE 68 ms | TR 2000 ms, TE 68 ms |
| e. Total number of Excitations or acquisitions per spectrum; NA per time-point; averaging method; total number of spectra | 320 transients (160 ON, 160 OFF), interleaved; 1 spectrum per voxel per session | 320 transients (160 ON, 160 OFF), interleaved; 1 spectrum per voxel per session |
| f. Additional sequence parameters (spectral width, number of spectral points, frequency offsets) | 2000 Hz spectral width, 2048 points, 1024 ms readout. Editing pulses ON 1.90 ppm, OFF 7.50 ppm | 2000 Hz spectral width, 2048 points, 1024 ms readout after removal of twofold oversampling (raw data 4000 Hz, 4096 points). Editing pulses ON 1.90 ppm, OFF 7.50 ppm |
| g. Water Suppression Method | MOIST, suppression bandwidth 140 Hz, offset 0 ppm, no water suppression prescan | Vendor water saturation, bandwidth 50 Hz, water suppression adjustment enabled |
| h. Shimming Method, reference peak, and thresholds for acceptance of shim | Pencil-beam automatic shim (PB-auto), second order | Advanced B0 shim with TrueForm B1 shimming, automatic adjustment tolerance |
| i. Triggering or motion correction method | None | None |
| **3. Data analysis methods and outputs** | | |
| a. Analysis software | Osprey 2.10 (LCModel fitting algorithm) | Osprey 2.10 (LCModel fitting algorithm) |
| b. Processing steps deviating from quoted reference or product | None | None |
| c. Output measure (e.g. absolute concentration, institutional units, ratio) | Primary: tissue-corrected, water-scaled concentration. Secondary: ratio to total creatine | Primary: tissue-corrected, water-scaled concentration. Secondary: ratio to total creatine |

| | | |
| --- | --- | --- |
| d. Quantification references and assumptions, fitting model assumptions | Internal water reference. Tissue correction for voxel-specific grey matter, white matter and CSF fractions using SPM12 segmentation, following Gasparovic et al. (2006) in the OspreyQuant module. GABA+ quantified from the difference spectrum using the default composite GABA plus co-edited MM3 model (coMM3 = '3to2MM', FWHM 14 Hz). Glx, tNAA, tCr, mI and tCho quantified from the unedited OFF spectrum. Sub-spectra fitted separately (fit style 'Separate') over 0.5 to 4.0 ppm, with the water reference fitted over 2.0 to 7.4 ppm. Macromolecule basis functions included. A fitting gap of 1.2 to 1.95 ppm was applied to the difference spectrum and no gap to the OFF spectrum. Vendor-specific simulated basis sets for MEGA-PRESS at TE 68 ms | Internal water reference. Tissue correction for voxel-specific grey matter, white matter and CSF fractions using SPM12 segmentation, following Gasparovic et al. (2006) in the OspreyQuant module. GABA+ quantified from the difference spectrum using the default composite GABA plus co-edited MM3 model (coMM3 = '3to2MM', FWHM 14 Hz). Glx, tNAA, tCr, mI and tCho quantified from the unedited OFF spectrum. Sub-spectra fitted separately (fit style 'Separate') over 0.5 to 4.0 ppm, with the water reference fitted over 2.0 to 7.4 ppm. Macromolecule basis functions included. A fitting gap of 1.2 to 1.95 ppm was applied to the difference spectrum and no gap to the OFF spectrum. Vendor-specific simulated basis sets for MEGA-PRESS at TE 68 ms |
| **4. Data Quality** | | |
| a. Reported variables (SNR, Linewidth with reference peaks) | Creatine SNR, water FWHM, creatine FWHM, residual water amplitude, frequency shift, relative residual amplitude | Creatine SNR, water FWHM, creatine FWHM, residual water amplitude, frequency shift, relative residual amplitude |
| b. Data exclusion criteria | Listwise exclusion of a spectrum if creatine SNR $<$ 10, water FWHM $>$ 13 Hz, or voxel placement rated poor. Surviving spectra additionally masked per metabolite where CRLB exceeded threshold | Listwise exclusion of a spectrum if creatine SNR $<$ 10, water FWHM $>$ 13 Hz, or voxel placement rated poor. Surviving spectra additionally masked per metabolite where CRLB exceeded threshold |
| c. Quality measures of postprocessing model fitting (e.g. CRLB, goodness of fit, SD of residual) | CRLB masking thresholds: GABA+ 20%, Glx 15%, tNAA 20%, tCr 20%, mI 20%, tCho 20%. Relative residual amplitude recorded | CRLB masking thresholds: GABA+ 20%, Glx 15%, tNAA 20%, tCr 20%, mI 20%, tCho 20%. Relative residual amplitude recorded |
| d. Sample Spectrum + voxel overlap | Figure 1 | Figure 1 |

Table S2. MRS quality metrics, CRLB values, and voxel tissue fractions for mPFC and PCC

| **mPFC** | HC SD | HC well-rested | IH | NT1 | NT2 | stat ($\chi^2$ / F) | p-value |
|---|---|---|---|---|---|---|---|
| CRLB | | | | | | | |
| *Glx* | 7.35 ± 7.57 | 6.21 ± 2.95 | 6.07 ± 4.25 | 8.20 ± 5.06 | 6.33 ± 3.85 | $\chi^2(4) = 6.40$ | 0.171 |
| *mI* | 7.94 ± 11.01 | 5.79 ± 3.90 | 4.93 ± 1.18 | 6.50 ± 3.52 | 6.73 ± 6.61 | $\chi^2(4) = 4.35$ | 0.361 |
| *tCho* | 3.24 ± 3.13 | 2.42 ± 0.96 | 2.32 ± 0.94 | 2.90 ± 1.21 | 2.60 ± 0.91 | $\chi^2(4) = 4.39$ | 0.355 |
| *tCr* | 2.47 ± 4.62 | 1.47 ± 0.77 | 1.29 ± 0.60 | 2.30 ± 1.84 | 1.67 ± 1.35 | $\chi^2(4) = 4.68$ | 0.322 |
| *tNAA* | 19.29 ± 73.63 | 1.37 ± 0.60 | 1.29 ± 0.53 | 2.00 ± 1.49 | 1.60 ± 1.30 | $\chi^2(4) = 3.52$ | 0.475 |
| *GABA+* | 4.82 ± 1.24 | 5.16 ± 3.45 | 4.68 ± 2.04 | 4.70 ± 1.34 | 4.80 ± 2.46 | $\chi^2(4) = 1.97$ | 0.741 |
| Quality parameters | | | | | | | |
| *Cr FWHM* | 7.40 ± 2.97 | 6.63 ± 1.93 | 6.68 ± 2.51 | 7.03 ± 1.88 | 6.35 ± 1.92 | $\chi^2(4) = 5.20$ | 0.267 |
| *Cr SNR* | 161.71 ± 42.55 | 163.87 ± 52.33 | 183.83 ± 54.56 | 174.70 ± 54.22 | 179.68 ± 40.43 | $F(4; 94) = 0.76$ | 0.552 |
| *freqShift* | -2.96 ± 1.28 | -2.30 ± 2.72 | -2.89 ± 1.61 | -3.25 ± 2.34 | -2.71 ± 1.52 | $\chi^2(4) = 4.41$ | 0.353 |
| *residual water amplitude* | 0.01 ± 0.01 | 0.00 ± 0.01 | 0.00 ± 0.00 | 0.01 ± 0.01 | 0.01 ± 0.01 | $\chi^2(4) = 5.75$ | 0.219 |
| *water FWHM* | 8.20 ± 1.52 | 7.37 ± 1.28 | 7.48 ± 1.25 | 7.70 ± 1.51 | 7.10 ± 1.41 | $\chi^2(4) = 6.99$ | 0.137 |
| Tissue fractions | | | | | | | |
| *fCSF* | 0.141 ± 0.045 | 0.145 ± 0.036 | 0.144 ± 0.026 | 0.166 ± 0.035 | 0.149 ± 0.028 | $F(8; 188) = 2.55$ | **0.012** |
| *fGM* | 0.519 ± 0.049 | 0.522 ± 0.055 | 0.488 ± 0.046 | 0.523 ± 0.040 | 0.510 ± 0.038 | | |
| *fWM* | 0.340 ± 0.040 | 0.333 ± 0.055 | 0.368 ± 0.051 | 0.311 ± 0.040 | 0.342 ± 0.046 | | |
| PCC | HC SD | HC well-rested | IH | NT1 | NT2 | stat ($\chi^2$ / F) | p-value |
| CRLB | | | | | | | |
| *Glx* | 4.50 ± 0.58 | 5.00 ± 2.29 | 4.60 ± 0.52 | 5.11 ± 0.78 | 4.62 ± 0.52 | $\chi^2(4) = 5.09$ | 0.278 |
| *mI* | 4.00 ± 0.00 | 5.67 ± 6.14 | 4.00 ± 1.05 | 3.78 ± 0.67 | 3.50 ± 0.53 | $\chi^2(4) = 2.19$ | 0.700 |
| *tCho* | 2.25 ± 0.50 | 2.33 ± 0.71 | 2.20 ± 0.42 | 2.56 ± 0.73 | 2.12 ± 0.35 | $\chi^2(4) = 2.75$ | 0.601 |
| *tCr* | 1.00 ± 0.00 | 1.22 ± 0.67 | 1.00 ± 0.00 | 1.11 ± 0.33 | 1.00 ± 0.00 | $\chi^2(4) = 2.51$ | 0.643 |
| *tNAA* | 1.00 ± 0.00 | 1.22 ± 0.67 | 1.00 ± 0.00 | 1.00 ± 0.00 | 1.00 ± 0.00 | $\chi^2(4) = 3.44$ | 0.486 |
| *GABA+* | 3.50 ± 1.00 | 3.89 ± 1.17 | 4.20 ± 0.63 | 4.22 ± 0.67 | 4.88 ± 0.64 | $\chi^2(4) = 8.30$ | 0.081 |
| Quality parameters | | | | | | | |
| *Cr FWHM* | 5.66 ± 0.48 | 5.15 ± 0.55 | 5.58 ± 0.62 | 5.37 ± 0.37 | 5.68 ± 0.60 | $F(4; 35) = 1.40$ | 0.254 |
| *Cr SNR* | 140.68 ± 20.26 | 175.45 ± 38.70 | 182.44 ± 24.82 | 190.35 ± 30.62 | 177.10 ± 25.91 | $F(4; 35) = 2.03$ | 0.111 |
| *freqShift* | -1.93 ± 0.46 | -2.68 ± 1.41 | -2.86 ± 1.17 | -2.49 ± 0.49 | -2.06 ± 0.65 | $\chi^2(4) = 5.00$ | 0.288 |
| *residual water amplitude* | 0.02 ± 0.01 | 0.01 ± 0.00 | 0.01 ± 0.01 | 0.01 ± 0.00 | 0.01 ± 0.00 | $\chi^2(4) = 8.96$ | 0.062 |
| *water FWHM* | 6.55 ± 0.28 | 6.23 ± 0.36 | 6.59 ± 0.68 | 6.29 ± 0.41 | 6.40 ± 0.44 | $F(4; 35) = 0.87$ | 0.491 |
| Tissue fractions | | | | | | | |
| *fCSF* | 0.085 ± 0.028 | 0.110 ± 0.026 | 0.112 ± 0.030 | 0.108 ± 0.028 | 0.119 ± 0.037 | $F(8; 70) = 1.12$ | 0.314 |
| *fGM* | 0.586 ± 0.054 | 0.589 ± 0.055 | 0.562 ± 0.044 | 0.546 ± 0.036 | 0.557 ± 0.046 | | |
| *fWM* | 0.329 ± 0.026 | 0.302 ± 0.055 | 0.326 ± 0.031 | 0.346 ± 0.041 | 0.324 ± 0.016 | | |

Abbreviations, CRLB, Cramer–Rao lower bound; fCSF, cerebrospinal fluid fraction; fGM, gray matter fraction; fWM, white matter fraction; freqShift, frequency shift; FWHM, full width at half maximum; GABA+, gamma aminobutyric acid plus macromolecules; Glx, glutamate plus glutamine; HC SD, healthy controls sleep deprived; HC well rested, healthy controls well rested; IH, idiopathic hypersomnia; mI, myo inositol; NT1, narcolepsy type 1; NT2, narcolepsy type 2; residual water ampl, residual water amplitude; SNR, signal to noise ratio; tCho, total choline; tCr, total creatine; tNAA, total N acetylaspartate

Table S3. Group differences in tCr-referenced metabolite ratios across hypersomnolence disorders and healthy controls.

*Well-rested HC vs NT1, NT2, IH, and between-patient contrasts*

**A. Primary metabolites ($GABA^+$, Glx, EI ratio)**

| Contrast | Voxel | Metabolite | Estimate | SE | df | CI (lower–upper) | t | p | p(FDR) |
|---|---|---|---|---|---|---|---|---|---|
| NT1 vs IH | mPFC | $GABA^+$/tCr | 0.15 | 0.07 | 70.01 | 0.01, 0.28 | 2.20 | 0.031 | 0.184 |

**B. Secondary metabolites (tNAA, tCho, mI)**

| Contrast | Voxel | Metabolite | Estimate | SE | df | CI (lower–upper) | t | p | p(FDR) |
|---|---|---|---|---|---|---|---|---|---|
| NT1 vs IH | mPFC | tCho/tCr | 0.09 | 0.04 | 69.45 | 0.01, 0.17 | 2.14 | 0.036 | 0.190 |
| HC vs NT1 | PCC | mI/tCr | -0.13 | 0.06 | 26.26 | -0.25, -0.02 | -2.41 | 0.023 | 0.099 |
| NT1 vs IH | PCC | mI/tCr | 0.11 | 0.05 | 25.73 | 0.01, 0.20 | 2.25 | 0.033 | 0.099 |

*Sleep-deprived HC vs NT1, NT2, IH*

**C. Primary metabolites ($GABA^+$, Glx, EI ratio)**

| Contrast | Voxel | Metabolite | Estimate | SE | df | CI (lower–upper) | t | p | p(FDR) |
|---|---|---|---|---|---|---|---|---|---|
| HC SD vs NT1 | mPFC | Glx/tCr | 0.21 | 0.08 | 72.81 | 0.05, 0.37 | 2.59 | 0.012 | **0.035*** |

**D. Secondary metabolites (tNAA, tCho, mI)**

| Contrast | Voxel | Metabolite | Estimate | SE | df | CI (lower–upper) | t | p | p(FDR) |
|---|---|---|---|---|---|---|---|---|---|
| HC SD vs NT1 | PCC | mI/tCr | -0.16 | 0.06 | 27.97 | -0.28, -0.04 | -2.72 | 0.011 | **0.033*** |

The EI ratio is identical under both referencing schemes (tCr cancels) and is reported in Table 2. Rows: contrasts with uncorrected $p < 0.05$; * $p(FDR) < 0.05$ (Benjamini-Hochberg within each metabolite, voxel and contrast family). Estimates from linear mixed models adjusted for age, sex, site and IQ; CI, uncorrected 95% confidence interval. Abbreviations: HC, healthy controls; HC SD, sleep-deprived healthy controls; NT1, narcolepsy type 1; NT2, narcolepsy type 2; IH, idiopathic hypersomnia; mPFC, medial prefrontal cortex; PCC, posterior cingulate cortex; $GABA^+$, gamma-aminobutyric acid plus macromolecules; Glx, glutamate plus glutamine; EI, excitatory–inhibitory ratio; tNAA, total N-acetylaspartate; tCho, total choline; mI, myo-inositol; tCr, total creatine; SE, standard error; CI, confidence interval; df, degrees of freedom; FDR, false discovery rate.

Table S4. Covariate-adjusted discrimination between each CDH subtype and well-rested healthy controls

**A. Primary metabolites ($GABA^+$, Glx, EI ratio)**

| Contrast | Metabolite | n | AUC (95% CI) | Higher in | p (permutation) |
|---|---|---|---|---|---|
| *mPFC* | | | | | |
| NT1 vs HC | Glx | 18/15 | 0.56 (0.37, 0.73) | HC | 0.608 |
| NT1 vs HC | $GABA^+$ | 20/16 | 0.53 (0.34, 0.77) | NT1 | 0.810 |
| NT1 vs HC | EI | 18/15 | 0.63 (0.45, 0.80) | HC | 0.204 |
| NT2 vs HC | Glx | 12/15 | 0.63 (0.41, 0.80) | NT2 | 0.291 |
| NT2 vs HC | $GABA^+$ | 13/16 | 0.60 (0.30, 0.83) | NT2 | 0.380 |
| NT2 vs HC | EI | 12/15 | 0.52 (0.22, 0.83) | HC | 0.913 |
| IH vs HC | Glx | 25/15 | 0.65 (0.49, 0.80) | IH | 0.113 |
| IH vs HC | $GABA^+$ | 26/16 | 0.60 (0.44, 0.74) | IH | 0.314 |
| IH vs HC | EI | 25/15 | 0.54 (0.39, 0.72) | HC | 0.687 |
| *PCC* | | | | | |
| NT1 vs HC | Glx | 9/8 | 0.57 (0.33, 0.83) | HC | 0.664 |
| NT1 vs HC | $GABA^+$ | 9/8 | 0.62 (0.33, 0.86) | NT1 | 0.418 |
| NT1 vs HC | EI | 9/8 | 0.71 (0.43, 0.89) | HC | 0.166 |
| NT2 vs HC | Glx | 7/8 | 0.52 (0.25, 0.79) | NT2 | 0.954 |
| NT2 vs HC | $GABA^+$ | 7/8 | 0.62 (0.25, 0.86) | NT2 | 0.471 |
| NT2 vs HC | EI | 7/8 | 0.61 (0.29, 0.86) | HC | 0.553 |
| IH vs HC | Glx | 10/8 | 0.57 (0.40, 0.78) | IH | 0.632 |
| IH vs HC | $GABA^+$ | 10/8 | 0.54 (0.31, 0.71) | HC | 0.829 |
| IH vs HC | EI | 10/8 | 0.51 (0.34, 0.71) | HC | 0.966 |

**B. Secondary metabolites (tNAA, tCho, mI)**

| Contrast | Metabolite | n | AUC (95% CI) | Higher in | p (permutation) |
|---|---|---|---|---|---|
| *mPFC* | | | | | |
| NT1 vs HC | tNAA | 20/16 | 0.63 (0.42, 0.78) | HC | 0.191 |
| NT1 vs HC | tCho | 20/16 | 0.59 (0.46, 0.75) | NT1 | 0.352 |
| NT1 vs HC | mI | 20/15 | 0.58 (0.34, 0.70) | HC | 0.445 |
| NT2 vs HC | tNAA | 13/16 | 0.50 (0.27, 0.73) | NT2 | 0.979 |
| NT2 vs HC | tCho | 13/16 | 0.69 (0.48, 0.85) | NT2 | 0.097 |
| NT2 vs HC | mI | 12/15 | 0.63 (0.37, 0.80) | NT2 | 0.269 |
| IH vs HC | tNAA | 26/16 | 0.64 (0.41, 0.80) | IH | 0.129 |
| IH vs HC | tCho | 26/16 | 0.66 (0.47, 0.79) | IH | 0.095 |
| IH vs HC | mI | 26/15 | 0.63 (0.43, 0.78) | IH | 0.171 |
| *PCC* | | | | | |
| NT1 vs HC | tNAA | 9/8 | 0.58 (0.31, 0.82) | HC | 0.588 |
| NT1 vs HC | tCho | 9/8 | 0.56 (0.26, 0.79) | NT1 | 0.733 |
| NT1 vs HC | mI | 9/7 | 0.86 (0.54, 0.95) | NT1 | 0.020 |
| NT2 vs HC | tNAA | 7/8 | 0.59 (0.25, 0.82) | HC | 0.604 |
| NT2 vs HC | tCho | 7/8 | 0.55 (0.23, 0.80) | HC | 0.793 |
| NT2 vs HC | mI | 7/7 | 0.65 (0.39, 0.86) | NT2 | 0.360 |
| IH vs HC | tNAA | 10/8 | 0.62 (0.39, 0.74) | IH | 0.393 |
| IH vs HC | tCho | 10/8 | 0.56 (0.35, 0.72) | IH | 0.679 |
| IH vs HC | mI | 10/7 | 0.56 (0.33, 0.76) | IH | 0.726 |

AUC of each metabolite after adjustment for age, sex, site and IQ: the metabolite was regressed on the covariates within each comparison (site left out when a comparison included one site) and the AUC computed from the residuals. AUC is the probability that a randomly chosen participant of the group in 'Higher in' has a higher adjusted value than one of the other group (0.5, chance). n, participants per group in the order of the contrast. 95% CI: percentile bootstrap (2000 resamples within each group, covariate regression refitted in each). p: two-sided permutation test (2000 permutations of the group labels), uncorrected (exploratory analysis, 36 comparisons). Abbreviations: AUC, area under the receiver operating characteristic curve; CI, confidence interval; EI ratio, excitation-inhibition ratio; $GABA^+$ [illegible]
